# Scaling integrated spatial proteomics through histological mapping reveals prognostic immune ecosystems in colorectal cancer

**DOI:** 10.64898/2026.11.30.26369340

**Authors:** Linghan Cai, Yi Huang, Yan Fu, Qian Pei, Xueying Wang, Songhan Jiang, Yunzhi Yan, Zheqi Hu, Fengchun Liu, Qianyan Long, Feifei Wu, Jinfan Zhang, Jian Liu, Tianyue Wang, Weiqin Zhao, Ziliang Feng, Xiaoguang Tu, Wei Zhu, Xiaoping Yi, Zhikang Wang

## Abstract

Clinicopathological staging incompletely captures prognostic heterogeneity in colorectal cancer, particularly in stage III disease. Molecularly defined tissue niches could offer prognostic insights, but heterogeneous protein panels and small cohorts limit large-scale analysis; although scalable, virtual staining requires error-prone, multistep processing to infer tissue characteristics. Here we present CIPHER, a framework that integrates heterogeneous spatial proteomics datasets across platforms and directly infers molecularly defined tissue niches from routine histology. CIPHER-SP integrated two spatial proteomics datasets with distinct antibody panels, identifying 40 tissue niches and establishing 2.3 million paired histology–proteomics patches for cross-modal learning, while outperforming comparator methods in data integration and protein imputation. Building on this reference, CIPHER-HE aligned histological and proteomic representations through contrastive learning, enabling direct niche inference without intermediate protein prediction or cell phenotyping. Applied to 4,285 hematoxylin-and-eosin-stained whole-slide images from 4,013 patients, CIPHER-HE outperformed pathology foundation models in niche retrieval and survival prediction. In 1,320 patients with stage III colorectal cancer from two independent cohorts, CIPHER identified NK-cell-associated and B-cell-associated niches linked to shorter and longer overall survival, respectively. Spatial analyses revealed tumor-cell enrichment around NK-cell-associated niches in tumor cores and stromal enrichment around B-cell-associated niches at invasive fronts, with both spatial ecosystems replicated across cohorts. Incorporating CIPHER-derived spatial features increased the concordance indices of clinicopathological models from 0.608 to 0.719 in the discovery cohort and from 0.621 to 0.699 in the validation cohort. CIPHER bridges spatial proteomics and routine histology for scalable spatial biomarker discovery and refined risk stratification.

## Introduction

Colorectal cancer (CRC) is among the most commonly diagnosed malignancies and remains a leading cause of cancer-related death worldwide^1–3^. Postoperative risk stratification relies primarily on clinicopathological features, including the depth of tumor invasion and the extent of lymph node involvement^4,5^. Yet patients assigned to the same anatomical stage can experience markedly different outcomes^6–8^. This limitation is particularly consequential in stage III disease, for which decisions regarding the intensity and duration of adjuvant chemotherapy rest largely on T and N categories that incompletely capture prognostic heterogeneity^9–11^. Accumulating evidence indicates that the tumor microenvironment provides prognostic information beyond conventional anatomical staging^12–15^. Within the tumor microenvironment, malignant, immune, and stromal cells form spatially organized tissue ecosystems defined by distinct cellular compositions and molecular states^16–18^. Systematic characterization of these ecosystems may clarify the biological basis of prognostic heterogeneity and enable more precise risk stratification.

Spatial proteomics enables molecular characterization of multicellular tissue niches while preserving intact tissue architecture, but high assay costs and technical complexity restrict its application to large patient cohorts^18–22^. Integrating existing datasets offers an opportunity to explore a broader range of tissue states and niches across studies without extensive new profiling^23–25^. However, differences in antibody panels, sample processing, staining, and imaging can obscure corresponding biological states and confound their identification across datasets. Recent representation-learning approaches, including VirTues^26^ and KRONOS^27^, have advanced the analysis of heterogeneous protein panels, but they do not reliably align corresponding molecular tissue niches across platforms and experimental conditions. More importantly, even with effective integration, patient numbers remain limited, constraining robust estimation and independent validation of niche-associated prognostic effects.

Routine hematoxylin and eosin (H&E) images provide a scalable route for extending molecularly informed tissue analysis to large clinical cohorts^28,29^. Existing virtual staining approaches, including HEX^30^ and GigaTIME^31^, predict individual protein expression from H&E images at the patch or pixel level. Patch-level predictions obscure fine-grained cellular composition and spatial organization^32^, whereas pixel-level predictions require subsequent cell segmentation, phenotyping, and neighborhood analysis to identify tissue niches^23^. Errors arising from protein reconstruction can propagate through these downstream analytical steps, potentially compromising tissue niche identification^19^. These limitations motivate a direct approach that learns molecularly defined tissue niche representations from measured spatial proteomics and transfers them to H&E images without intermediate protein prediction or cell phenotyping.

Here, we present Cross-Panel Integration of Proteomics for Histopathology-based Ecosystem Representation (CIPHER), a computational framework that integrates heterogeneous spatial proteomics datasets across platforms and directly infers molecularly defined tissue niches from routine histology. CIPHER comprises two complementary modules. CIPHER-SP integrates CODEX^18^ and ORION^33^ datasets across distinct protein panels and experimental batches to establish a cross-platform reference comprising 2.3 million (2,319,915) paired histology-proteomics patches for cross-modal learning. It resolved 40 fine-grained, molecularly defined tissue niches and achieved an average cross-platform integration score of 0.66 on held-out specimens, significantly outperforming proteomics foundation models^26,27^ in data integration and protein imputation. Building on these integrated representations, CIPHER-HE enables direct inference of molecularly defined tissue niches from H&E images, bypassing intermediate protein prediction and cell phenotyping. CIPHER-HE achieved an ACC@10 of 0.824 for cross-modal niche retrieval and outperformed existing pathology foundation models^34–39^ in H&E-based intra-modal retrieval. Applied to 4,285 H&E-stained whole-slide images (WSIs) from 4,013 patients across multiple centers, CIPHER-HE achieved concordance indices (C-indices) of 0.673–0.741 for cancer prognosis, representing a mean absolute C-index improvement of 0.028 over the best-performing benchmarks. CIPHER thus transforms heterogeneous spatial proteomics datasets with limited patient numbers into a reusable molecular reference for population-scale tissue analysis from routine histology.

We further applied CIPHER to 1,320 patients with stage III CRC across two independent cohorts, comprising 930 patients in discovery and 390 in validation. CIPHER identified an NK-cell-associated niche and a B-cell-associated niche linked to shorter and longer overall survival, respectively. Spatial analyses further revealed tumor-cell enrichment around NK-cell-associated niches in tumor cores and stromal enrichment around B-cell-associated niches at invasive fronts, with both spatial ecosystems replicated across cohorts. Incorporating these CIPHER-derived spatial features into conventional clinicopathological models increased the C-index from 0.608 to 0.719 in the discovery cohort and from 0.621 to 0.699 in the independent validation cohort. These findings connect molecularly informed tissue organization with patient outcomes and highlight the potential of routine histology for population-scale spatial biomarker discovery and refined clinical risk stratification.

## Results

### 1. Overview of CIPHER-SP and CIPHER-HE

We developed CIPHER to integrate spatial proteomics data across platforms (CIPHER-SP) and transfer protein-informed tissue representations to routine histopathology (CIPHER-HE), enabling large-scale analysis of clinically relevant tissue organization in colorectal cancer (CRC; Fig. 1). Paired spatial proteomics and H&E data were obtained from 75 patients across two datasets. The CODEX^18^ dataset comprised 140 tissue microarray (TMA) cores from 35 patients profiled with 56 protein markers, whereas the ORION^33^ dataset comprised 41 whole-tissue sections from 40 patients profiled with 17 protein markers; 15 markers were shared between the two platforms (Fig. 1a). Large-scale clinical analyses included 4,285 H&E whole-slide images (WSIs) from 4,013 patients. The internal XHCSU cohort comprised 2,897 patients, including 930 with stage III CRC, the public TCGA-CRC and CPTAC-CRC cohorts comprised 726 patients and 998 WSIs, and the independent YCH cohort comprised 390 patients with stage III CRC (Fig. 1a; Supplementary Fig. 1; Supplementary Tables 1 and 2).

**Figure 1.**
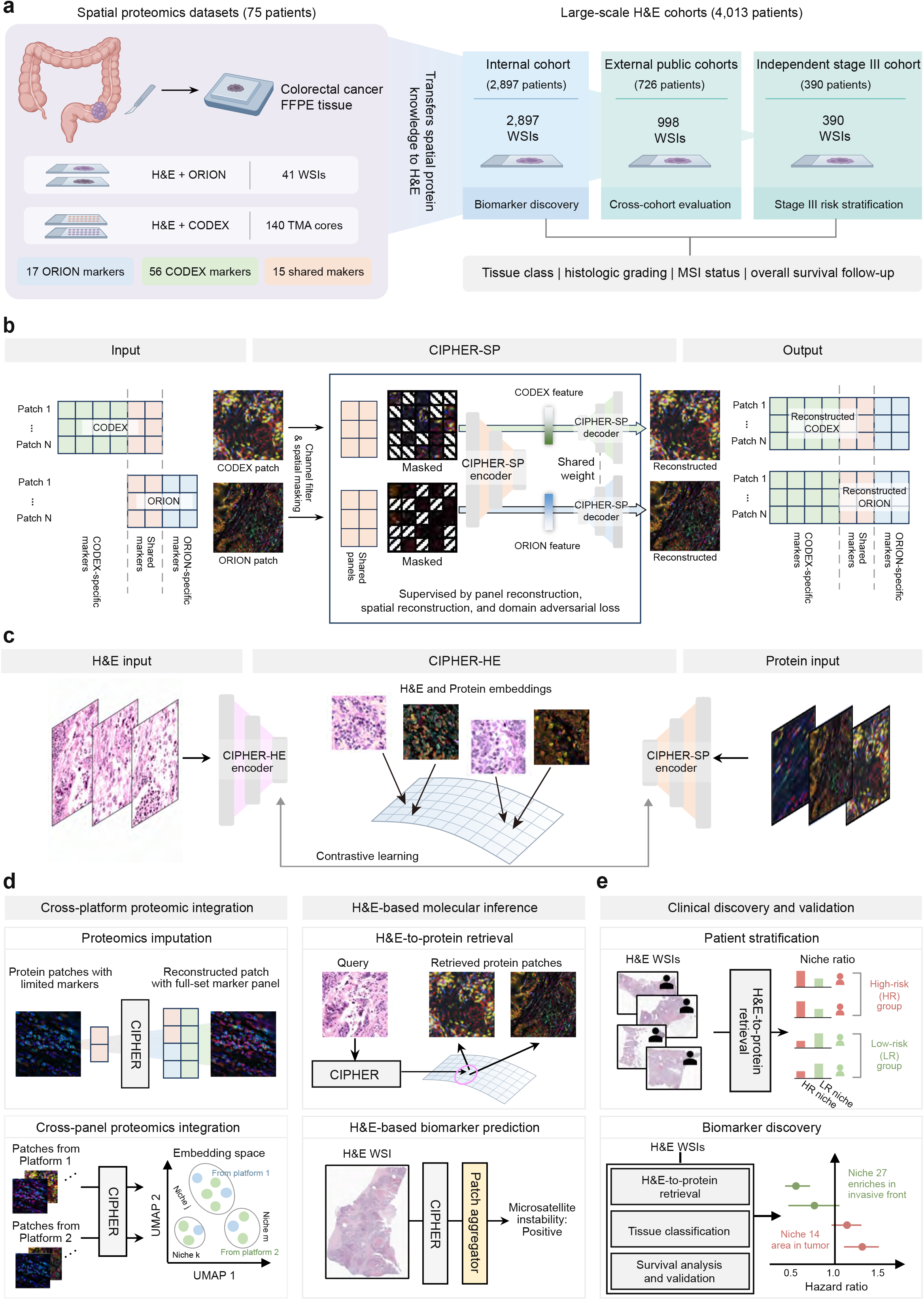
CIPHER integrates cross-panel spatial proteomics and transfers protein-defined tissue states to routine histopathology. **a,** Study design and datasets. Paired H&E and spatial proteomics data were obtained from 75 patients, comprising 140 CODEX tissue microarray cores from 35 patients profiled with 56 protein markers and 41 ORION whole-tissue sections from 40 patients profiled with 17 markers. Fifteen protein markers were shared between the two platforms. Spatial proteomic knowledge was transferred to large-scale H&E cohorts: an internal cohort, the TCGA-CRC and CPTAC-CRC public cohorts, and an independent stage III cohort. The H&E cohorts included 4,285 WSIs from 4,013 patients, with tissue-class, histological-grading, MSI-status and overall-survival information available for downstream analyses and biomarker discovery. **b,** CIPHER-SP architecture for self-supervised cross-panel spatial protein representation learning. Shared-marker channels from CODEX and ORION patches underwent spatial masking before processing by a shared protein encoder. The CIPHER-SP decoder was applied to CODEX and ORION representations to reconstruct the union of the two protein panels, with reconstruction supervision restricted to the channels experimentally measured by the corresponding platform. Training combined channel-reconstruction, spatial-reconstruction and domain-adversarial objectives. **c,** CIPHER-HE architecture for cross-modal alignment of histopathology and spatial protein representations. The CIPHER-HE encoder was trained by contrastive learning using spatially registered H&E and protein patches, with the frozen CIPHER-SP encoder providing the corresponding protein representations. **d,** Downstream applications of CIPHER, including proteomics imputation, cross-panel proteomics integration, H&E-to-protein retrieval and H&E-based biomarker prediction. **e,** Clinical discovery and validation using H&E WSIs, including patient stratification based on retrieved niche ratios and spatial biomarker discovery integrating H&E-to-protein retrieval, tissue classification, survival analysis and validation. FFPE, formalin-fixed, paraffin-embedded; H&E, hematoxylin and eosin; TMA, tissue microarray; WSI, whole-slide image.

CIPHER-SP is a self-supervised framework based on a masked autoencoder^40^, consisting of a protein encoder and a decoder shared across CODEX and ORION data (Fig. 1b; Methods). The encoder learns representations from proteins measured by both platforms, while the decoder reconstructs the full set of proteins covered by their combined panels. During training, reconstruction losses are computed only for proteins measured by each platform, while spatial masking encourages the model to capture relationships among proteins and spatial dependencies within tissues, respectively. These reconstruction objectives are combined with domain-adversarial learning to reduce platform-specific variation and promote a shared representation space. We jointly clustered patch-level representations from both platforms to identify protein-defined tissue niches.

To transfer these molecularly informed representations to routine histology, we trained CIPHER-HE using spatially registered proteomics and H&E patches (Fig. 1c; Methods). The pretrained CIPHER-SP encoder was kept frozen to provide reference proteomic representations, while contrastive learning^41^ aligned matched H&E and proteomic patches within a shared embedding space. Unlike virtual staining, which predicts individual protein channels from H&E images, CIPHER-HE assigns each H&E patch the niche identity of its nearest measured proteomic references in this space (Methods). This alignment enables the direct inference and spatial mapping of molecularly defined tissue niches from H&E images, without reconstructing protein maps, phenotyping cells or requiring molecular measurements.

CIPHER supports a range of downstream applications, including patch-level protein imputation, cross-panel proteomics integration, and intra- and cross-modal retrieval, as well as slide-level biomarker prediction and prognostic modeling (Fig. 1d). We further applied CIPHER to large-scale histology cohorts to investigate the prognostic relevance of tissue niches and their spatial organization in stage-III CRC (Fig. 1e). Specifically, we identified prognostic niches based on patient-level niche abundance and subsequently characterized higher-order spatial features reflecting the spatial interactions among tissue niches.

### 2. CIPHER-SP enables cross-panel spatial proteomics integration and imputation

Integrating spatial proteomics across distinct protein panels requires minimizing platform-specific variation while preserving the complementary biological information captured by each platform. CIPHER-SP addresses this challenge by learning shared representations from 15 markers common to CODEX and ORION and reconstructing the full set of markers covered by both panels (Fig. 2a; Supplementary Fig. 1f). We evaluated cross-platform integration and cross-panel protein imputation on held-out specimens, including 20 CODEX tissue microarray (TMA) cores from five patients and 11 ORION tissue sections from ten patients (Methods).

**Figure 2.**
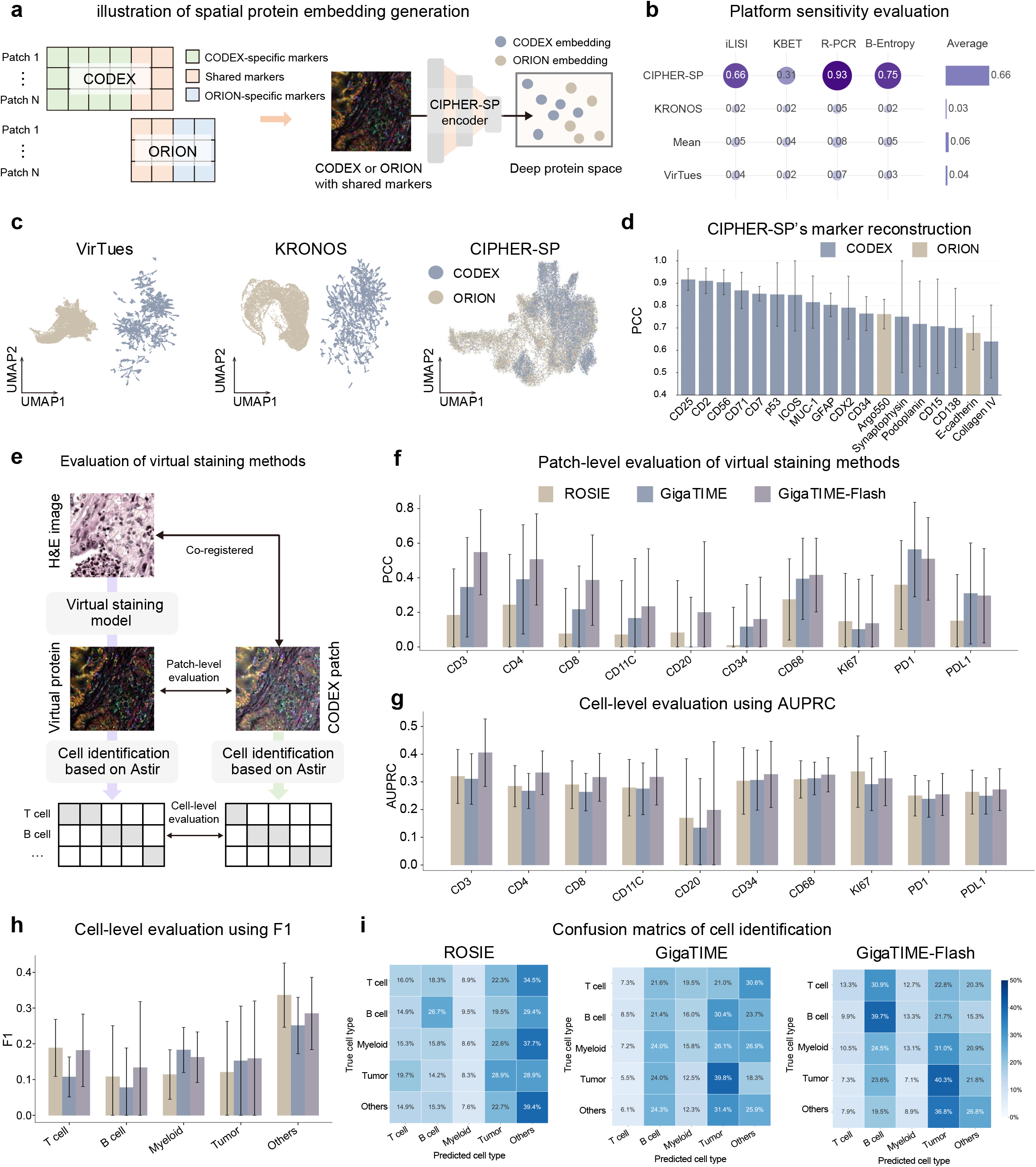
CIPHER-SP integrates spatial proteomic panels and reconstructs platform-specific markers. **a,** Generation of spatial protein embeddings from markers shared between CODEX and ORION. CIPHER-SP and all benchmark methods received the same 15 shared protein markers and Hoechst nuclear channel as input. **b,** Cross-platform integration performance of CIPHER-SP, KRONOS, a shared-marker mean-intensity baseline and VirTues. Integration was evaluated using normalized integration local inverse Simpson’s index (iLISI), the k-nearest-neighbor batch-effect test (kBET), reversed principal-component regression for batch (R-PCR) and normalized batch entropy (B-Entropy). Values within circles show individual metric scores, and bars show their unweighted mean. Higher values indicate better cross-platform integration. **c,** UMAP visualization of held-out CODEX and ORION patches represented by VirTues, KRONOS and CIPHER-SP. **d,** Imputation of selected platform-specific markers excluded from the encoder input. Bars show the mean Pearson correlation coefficient between reconstructed and experimentally measured marker expression across held-out specimens; error bars show s.d. Cross-platform integration and marker imputation were evaluated in 20 held-out CODEX tissue microarray cores and 11 held-out ORION sections. **e,** Evaluation workflow for virtual protein reconstruction from spatially co-registered H&E and CODEX images. Virtual protein maps generated by ROSIE, GigaTIME and GigaTIME-Flash were compared with experimentally measured CODEX maps at the patch level and after application of the same Astir-based cell-identification workflow. **f,** Patch-level Pearson correlation coefficients between virtual and measured protein expression for representative immune and functional markers. **g,** Cell-level area under the precision-recall curve for marker detection after cell identification from virtual protein maps. **h,** Cell-level F1 scores for broad cell classes. In **f–h**, bars show means and error bars show s.d. across held-out specimens. **i,** Confusion matrices comparing cell identities inferred from virtual protein maps with those inferred from experimentally measured CODEX maps. AUPRC, area under the precision-recall curve; PCC, Pearson correlation coefficient; UMAP, uniform manifold approximation and projection.

To assess cross-platform integration, we benchmarked CIPHER-SP against VirTues^26^, KRONOS^27^ and a mean-intensity baseline, using the same 15 shared markers as input for all methods (Fig. 2b; Supplementary Fig. 2b-d; Supplementary Tables 5 and 6). Integration performance was evaluated using four complementary metrics: normalized integration local inverse Simpson’s index^42,43^ (iLISI), k-nearest-neighbor batch-effect test^44^ (kBET), reversed principal-component regression^44^ (R-PCR) and batch entropy^45^, with higher values indicating better integration (Methods). CIPHER-SP achieved an average score of 0.66, an order of magnitude higher than KRONOS (0.03), VirTues (0.04) and the mean-intensity baseline (0.06) (Fig. 2b). Uniform manifold approximation and projection^46^ (UMAP) visualization revealed marked platform-specific separation in the representations generated by VirTues and KRONOS, whereas CIPHER-SP produced substantially greater intermixing of patches (Fig. 2c; Supplementary Fig. 2d).

We next evaluated the ability of CIPHER-SP to impute proteins absent from the encoder input (Fig. 2d; Supplementary Fig. 3a-g; Methods). Using only the 15 shared markers, CIPHER-SP reconstructed 41 CODEX-specific and two ORION-specific proteins (Supplementary Table 3). Predicted protein expression showed strong agreement with experimental measurements, achieving mean marker-wise Pearson correlation coefficients (PCCs) of 0.848 and 0.740 for CODEX and ORION, respectively. Individual PCCs ranged from 0.665 for Collagen IV to 0.947 for LAG-3, and representative reconstructed markers also preserved the experimentally observed spatial expression patterns (Fig. 2d; Supplementary Fig. 3). These results show that CIPHER-SP captures molecular relationships among shared markers that enable imputation of platform-specific proteins.

Having established a shared molecular representation across spatial proteomics platforms, we next examined how molecular information could be transferred to routine H&E images. Existing histology-to-proteomics approaches commonly reconstruct virtual protein maps from H&E images and then identify cells and niches from these predicted maps. To assess the reliability of this multistep strategy, we evaluated three representative virtual-staining methods ROSIE^28^, GigaTIME^31^ and GigaTIME-Flash^47^, using spatially co-registered H&E and CODEX patches (Fig. 2e; Methods). Performance was assessed at both the patch and cell levels (Fig. 2f–i; Supplementary Fig. 4). Patch-level performance varied substantially across proteins, with mean PCC of below 0.16 for CD34 and 0.20 for CD20, respectively (Fig. 2f). These limitations became more pronounced after cell identification. Marker-level AUPRCs ranged from 0.13 to 0.41, and mean F1 scores for T cells, B cells, myeloid cells and tumor cells remained below 0.20 for all three methods (Fig. 2g,h). Consistently, confusion matrices revealed substantial misclassification among cell types, with correct-classification proportions ranging from 7.3% to 40.3% across cell classes and methods (Fig. 2i). These findings show that errors in virtual protein reconstruction propagate to, and are amplified by, downstream cellular characterization. They motivated the design of CIPHER-HE, which bypasses this cascade by assigning niche identities directly from measured proteomic references rather than from predicted protein maps.

### 3. CIPHER-SP resolves biologically distinct tissue niches

Having established a shared representation space across spatial proteomics platforms, we next investigated its ability to capture biologically meaningful tissue organization (Fig. 3; Supplementary Fig. 5; Supplementary 6a). Joint clustering of patch-level representations from the training spatial proteomics specimens identified 40 molecularly defined tissue niches (Fig. 3a; Supplementary Fig. 5c; Methods).

**Figure 3.**
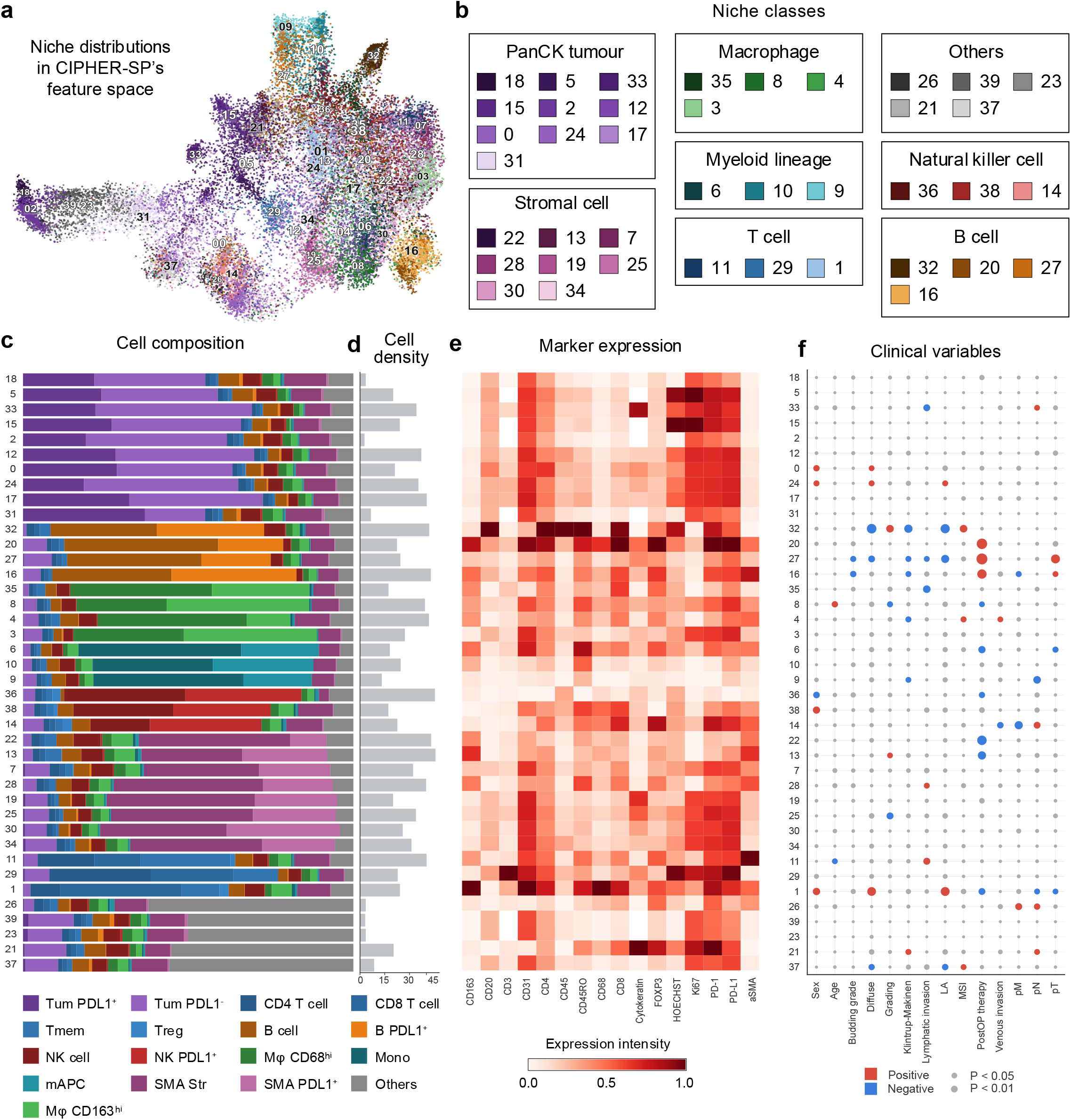
CIPHER-SP resolves molecularly and clinically distinct tissue niches. **a,** UMAP visualization of the shared CIPHER-SP representation space for patches from CODEX cores and ORION sections, colored by the 40 protein-defined tissue niches. UMAP was used for visualization only. **b,** Assignment of the 40 niches to eight broad biological classes according to their dominant cellular composition and protein-expression profiles: PanCK tumor, stromal cell, macrophage, myeloid lineage, T cell, B cell, natural killer cell and other niches without a dominant lineage-associated population. **c,** Cell-type composition of each niche, calculated from post hoc cell segmentation and harmonized cell annotations. See Supplementary Table 21 for the full names of cell types. **d,** Mean number of segmented cells per patch assigned to each niche. **e,** Normalized protein-marker expression profiles across the 40 niches. Marker intensities were processed separately by platform before visualization. **f,** Associations between patient-level relative niche abundance and clinicopathological or treatment characteristics. Associations were assessed using two-sided Wilcoxon rank-sum tests for binary variables and Kruskal–Wallis tests for variables with more than two categories, with Benjamini–Hochberg adjustment for multiple testing. LA, lymphoid aggregates; MSI, microsatellite instability; NK, natural killer; PanCK, pan-cytokeratin; PostOP therapy, postoperative therapy; pM, pathological M stage; pN, pathological N stage; pT, pathological T stage; UMAP, uniform manifold approximation and projection.

Based on their dominant cellular populations, the 40 niches were grouped into eight broad classes: PanCK tumor, stromal cell, macrophage, myeloid lineage, T cell, B cell, natural killer (NK) cell and lineage-unassigned niches (Fig. 3b). Within these categories, individual niches exhibited distinct cellular compositions, densities and protein expression profiles, revealing substantial heterogeneity beyond broad cell-lineage classifications (Fig. 3c–e; Supplementary Fig. 5b). For instance, PanCK-positive tumor niches differed in their proportions of PD-L1-positive and PD-L1-negative tumor cells and associated immune and stromal populations, while B-cell niches showed varying proportions of PD-L1-positive and PD-L1-negative B cells, distinguishing Niche 20 from Niches 16 and 32. Cell density also varied across niches, with a lower density in PanCK tumor Niche 31 than in Niche 17 (Fig. 3d). Protein expression profiles supported the broad niche assignments and revealed further heterogeneity (Fig. 3e): B-cell niches expressed CD20; T-cell niches expressed CD3, CD4 and/or CD8; macrophage niches expressed CD68 and CD163; and several stromal niches expressed alpha-smooth muscle actin. Additional heterogeneity was evident among PanCK-positive tumor niches, with Niche 33 showing prominent cytokeratin expression and Niches 5 and 15 exhibiting elevated Ki67, PD-1 and PD-L1 signals (Fig. 3e).

To investigate the clinical relevance of these molecularly defined niches, we examined associations between patient-level niche abundance and clinicopathological and treatment characteristics (Fig. 3f; Methods). Although both B-cell-associated Niches 27 and 32 were negatively associated with the Klintrup–Mäkinen score^48^, a histopathological measure of inflammatory infiltration at the invasive tumor margin, they exhibited distinct associations with other clinicopathological features. Niche 27 was negatively associated with tumor budding grade and lymphatic invasion but positively associated with pathological T stage, whereas Niche 32 was positively associated with tumor grade and enriched in tumors with microsatellite instability. These findings demonstrate that niches sharing the same dominant cellular lineage can exhibit distinct clinicopathological associations, revealing heterogeneity beyond conventional cell-type classifications. Collectively, the 40 molecularly defined niches provide a fine-grained proteomic reference for subsequent transfer to H&E images and large-scale tissue ecosystem characterization.

### 4. CIPHER-HE transfers protein-defined tissue niches to routine histopathology

To extend molecularly defined niche analysis to cohorts without spatial proteomics, we developed CIPHER-HE to align spatially matched H&E and proteomic patch representations through contrastive learning (Fig. 1c). We systematically evaluated CIPHER-HE across three levels: representation retrieval, including intra-modal H&E and cross-modal H&E–proteomics retrieval; tissue niche mapping, by assessing agreement between H&E- and proteomics-derived niche assignments; and WSI-based clinical prediction, including overall survival (OS), microsatellite instability (MSI) status and histological grade, using held-out specimens and independent colorectal cancer cohorts (Fig. 4; Supplementary Figs. 6–8; Methods).

**Figure 4.**
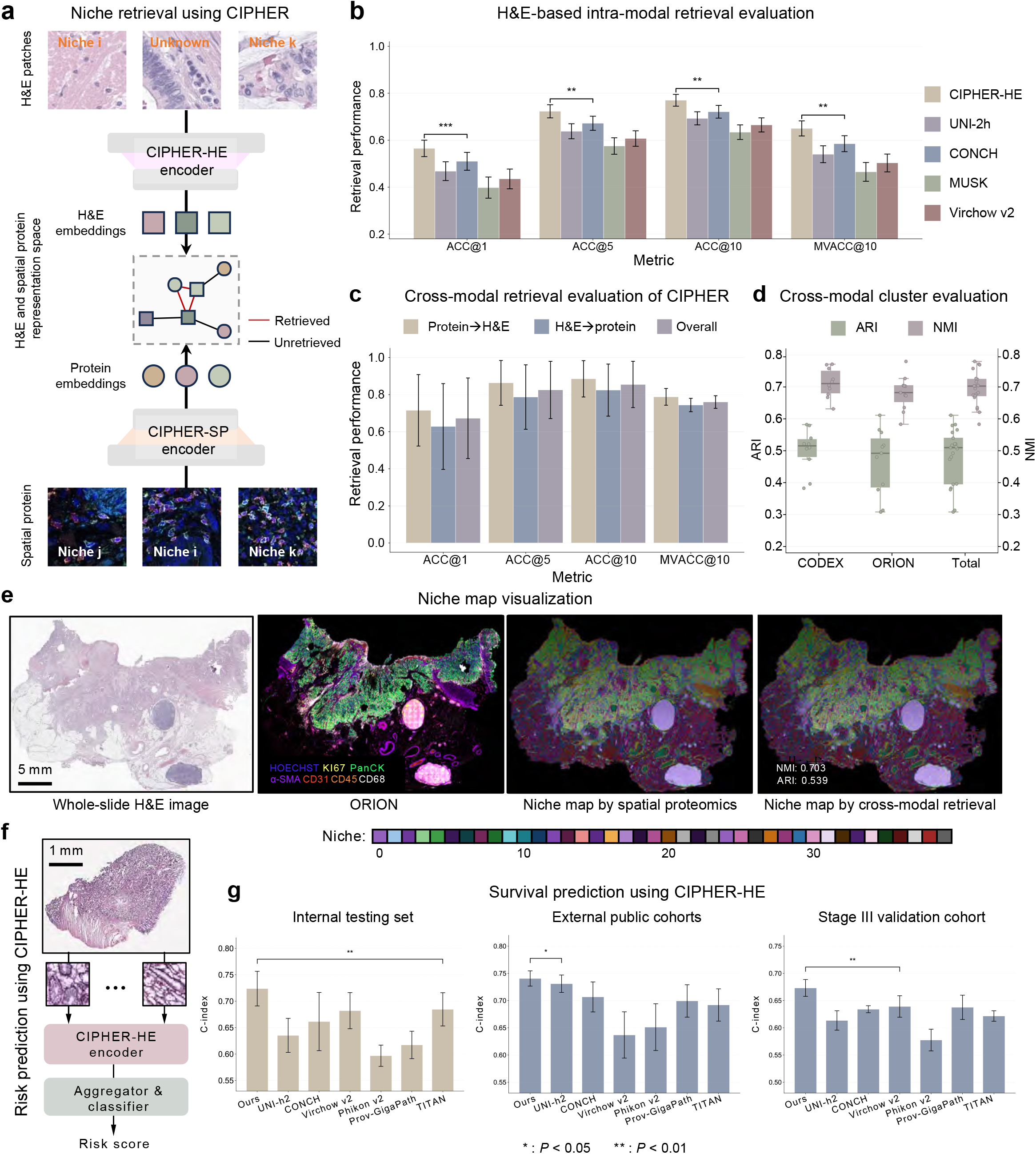
CIPHER-HE transfers protein-defined tissue niches to routine histopathology. **a,** Schematic of cross-modal retrieval between H&E and spatial protein patches in the aligned CIPHER representation space. Red lines indicate retrieved pairs and black lines indicate unretrieved pairs. **b,** H&E-based intra-modal retrieval of protein-defined niche labels by CIPHER-HE and the pathology foundation models UNI-2h, CONCH, MUSK and Virchow v2. Retrieval was considered correct when the query and retrieved reference patches shared the same protein-defined niche label. Significance brackets compare CIPHER-HE with the second-best model. **c,** Cross-modal retrieval performance in held-out, spatially registered specimens. Retrieval was evaluated from protein to H&E, from H&E to protein and across both directions using accuracy at ranks 1, 5 and 10 and majority-vote accuracy at rank 10. Bars in **b,c** show the unweighted mean across held-out specimens; error bars indicate s.d. **d,** Agreement between CIPHER-SP-derived protein niche labels and CIPHER-HE-derived H&E niche assignments in held-out CODEX, ORION and pooled specimens, quantified using the adjusted Rand index and normalized mutual information. Box plots show the median and interquartile range; whiskers extend to 1.5 times the interquartile range, and points represent individual specimens. **e,** Representative ORION whole-tissue section showing the whole-slide H&E image, multiplexed ORION protein image, CIPHER-SP-derived niche map generated from spatial proteomics and corresponding CIPHER-HE-derived niche map generated through H&E-to-protein cross-modal retrieval. **f,** Patient-level survival-prediction workflow based on aggregation of CIPHER-HE patch representations. **g,** C-index comparison of CIPHER-HE and histopathology foundation models in the internal test cohort, public external cohorts and independent stage III validation cohort. Bars show mean and error bars show s.d. across five run-specific models. Significance brackets compare CIPHER-HE with the second-best model in each cohort; pairwise differences were evaluated using paired patient-level bootstrap resampling. *P < 0.05; **P < 0.01; ***P < 0.001. ACC@k, accuracy at rank k; ARI, adjusted Rand index; MVACC@10, majority-vote accuracy at rank 10; NMI, normalized mutual information.

To evaluate H&E-based intra-modal niche retrieval, we benchmarked CIPHER-HE against existing histopathology foundation models using held-out H&E patches as queries and training-set patches as references (Fig. 4a,b; Methods). Each H&E patch was assigned the niche label of its spatially matched proteomic patch, enabling evaluation of retrieval accuracy against proteomics-derived niche identities. CIPHER-HE achieved Acc@1, Acc@5, Acc@10 and MVAcc@10 values of 0.565, 0.723, 0.770 and 0.650, respectively, outperforming UNI-2h^35^, CONCH^34^, MUSK^37^ and Virchow v2^49^ across all four metrics (P < 0.001 for Acc@1 and P < 0.01 for the remaining metrics compared with the second-best model, CONCH; Fig. 4b).

Cross-modal retrieval was subsequently assessed between the two modalities (Fig. 4a,c; Supplementary Fig. 6a; Methods). Proteomics-to-H&E retrieval achieved Acc@1, Acc@5, Acc@10 and MVAcc@10 values of 0.715, 0.863, 0.885 and 0.788, respectively, whereas H&E-to-proteomics retrieval yielded corresponding values of 0.628, 0.787, 0.824 and 0.744 (Fig. 4c). To enable niche inference directly from H&E images, we adopted the H&E-to-proteomics retrieval strategy, assigning each H&E patch the majority niche label among its ten nearest proteomic references. These assignments were subsequently used to generate H&E-derived tissue niche maps, which showed strong agreement with the protein-defined maps (Methods). The median normalized mutual information^50^ (NMI) and adjusted Rand index^51^ (ARI) values were 0.710 and 0.515, respectively, for CODEX and 0.682 and 0.492, respectively, for ORION (Fig. 4d). Representative whole-section maps further confirmed this spatial agreement (Fig. 4e; Supplementary Fig. 6b,c).

To evaluate the prognostic utility of CIPHER-HE, we used TransMIL^52^ to aggregate CIPHER-HE patch representations for patient-level overall survival (OS) prediction (Fig. 4f; Supplementary Fig. 7d; Methods). Models were trained in the internal training cohort across five independent runs and evaluated in the internal test cohort, public external cohorts and an independent stage III CRC cohort. CIPHER-HE achieved a mean concordance index (C-index) of 0.724 in the internal test cohort, outperforming six histopathology foundation models (UNI-2h^35^, CONCH^34^, Virchow v2^49^, Phikon v2^53^, Prov-GigaPath^39^ and TITAN^38^; C-indices, 0.596–0.684). This advantage extended to the public external cohorts (0.741 versus 0.637–0.731) and the independent stage III cohort (0.673 versus 0.577–0.639), with significant improvements over the strongest comparator in each setting. CIPHER-HE also outperformed its baseline, UNI-2h, in WSI-based prediction of microsatellite instability (MSI) status and histological grade, while remaining competitive with other evaluated models (Supplementary Fig. 7e,g; Methods).

Collectively, these results demonstrate that CIPHER-HE enables molecularly informed tissue niche inference and spatial mapping from routine H&E images, while supporting patient-level prognostic modeling and WSI-based clinical prediction across independent cohorts.

### 5. Patient-level niche profiles identify prognostic ecosystems in stage III colorectal cancer

Patients with stage III CRC can experience markedly different outcomes despite sharing the same anatomical stage^7,11^. To investigate its association with tissue ecosystem composition, we analyzed patient-level niche abundance and overall survival (OS) in 930 patients from the XHCSU discovery cohort and 390 patients from the independent YCH validation cohort (Fig. 5; Supplementary Fig. 9; Methods).

**Figure 5.**
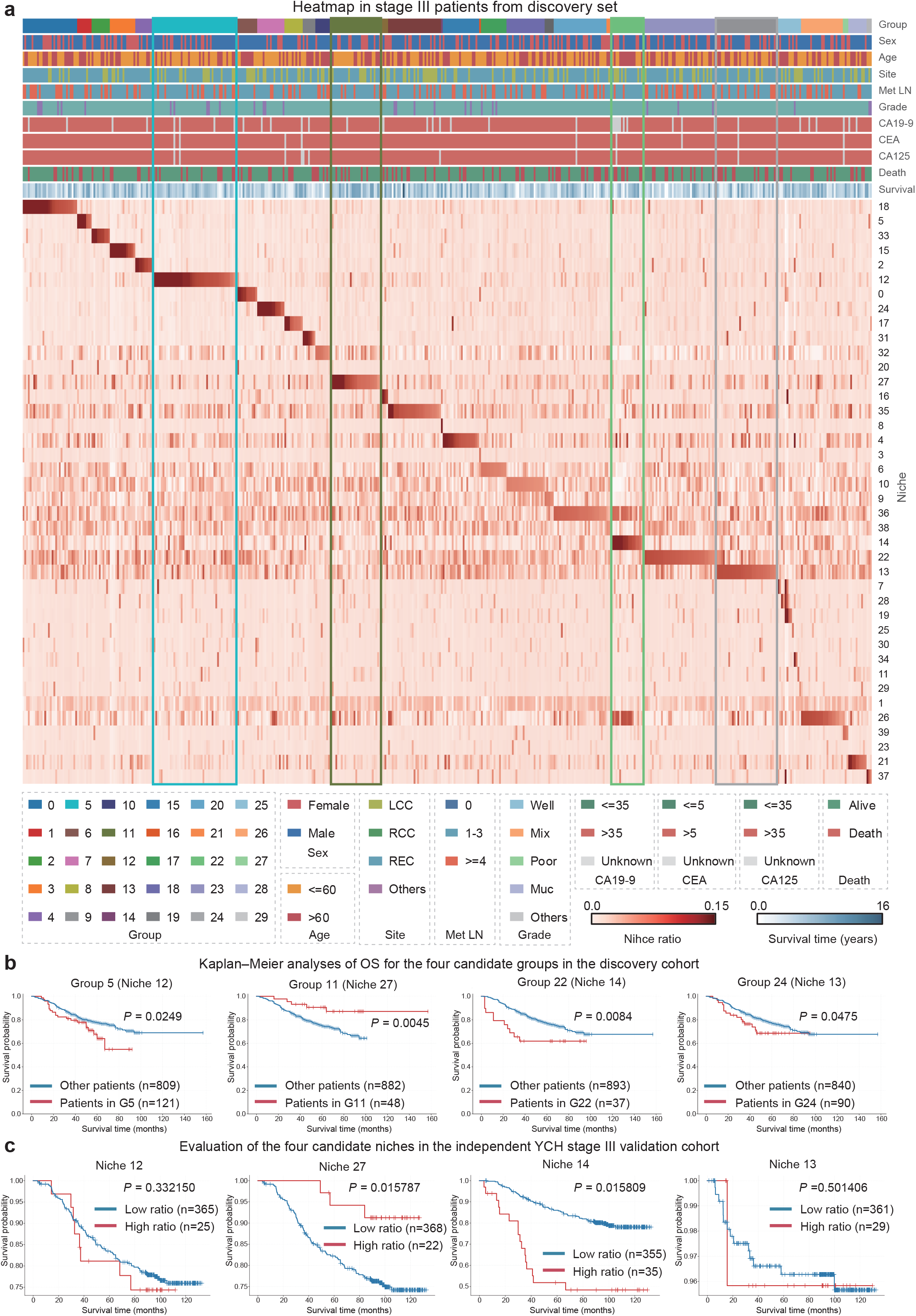
Patient-level niche profiles identify prognostic tissue ecosystems in stage III colorectal cancer. **a,** Heat map of patient-level niche-abundance profiles in the XHCSU stage III discovery cohort (n = 930). Columns represent patients and rows represent the 40 protein-defined tissue niches. Patients are arranged into 30 groups according to their predominant niche. Clinicopathological characteristics and survival outcomes are shown above the heat map; colored outlines indicate the four groups nominated for validation. **b,** Kaplan–Meier analyses of OS for the four candidate groups in the discovery cohort. Group 5, dominated by Niche 12, showed shorter OS than the remaining patients (121 versus 809 patients; P = 0.0249). Group 11, dominated by Niche 27, showed longer OS (48 versus 882 patients; P = 0.0045). Group 22, dominated by Niche 14, showed shorter OS (37 versus 893 patients; P = 0.0084). Group 24, dominated by Niche 13, also showed shorter OS (90 versus 840 patients; P = 0.0475). **c,** Evaluation of the four candidate niches in the independent YCH stage III validation cohort (n = 390). For each candidate niche, patients with that niche as their predominant niche (high-ratio group) were compared with all remaining patients (low-ratio group); no separate niche-abundance threshold was applied. Niche 27-predominant profiles were associated with longer OS (22 versus 368 patients; P = 0.0158), whereas Niche 14-predominant profiles were associated with shorter OS (35 versus 355 patients; P = 0.0158). Associations for Niche 12 (25 versus 365 patients; P = 0.3322) and Niche 13 (29 versus 361 patients; P = 0.5014) were not reproduced. Nominal P values in **b,c** were calculated using two-sided log-rank tests; tick marks indicate censored observations. CA19-9, carbohydrate antigen 19-9; CA125, carbohydrate antigen 125; CEA, carcinoembryonic antigen; LCC, left-sided colon cancer; Met LN, metastatic lymph nodes; OS, overall survival; RCC, right-sided colon cancer; REC, rectal cancer.

Patient-level niche-abundance profiles were constructed by aggregating CIPHER-HE-derived niche assignments across available whole-slide images (WSIs). Patients were classified according to their most abundant niche, with groups containing fewer than 23 patients merged into the same broad biological class according to predefined criteria (Methods). This yielded 30 patient groups characterized by their predominant tissue niches.

We screened for prognostic associations by comparing OS between each niche-dominant patient group and all remaining patients in the discovery cohort (Fig. 5b). Four groups showed nominally significant survival differences: Groups 5, 24 and 22, dominated by tumor-associated Niche 12 (121 versus 809 patients; log-rank P = 0.0249), stromal-associated Niche 13 (90 versus 840 patients; P = 0.0475) and NK-cell-associated Niche 14 (37 versus 893 patients; P = 0.0084), respectively, were associated with shorter OS, whereas Group 11, dominated by B-cell-associated Niche 27, was associated with longer OS (48 versus 882 patients; P = 0.0045).

We subsequently evaluated these four candidate niches in the independent YCH validation cohort (Fig. 5c). Patients with Niche 14-dominant profiles consistently showed shorter OS (35 versus 355 patients; log-rank P = 0.0158), whereas those with Niche 27-dominant profiles showed longer OS (22 versus 368 patients; P = 0.0158). The associations for Niche 12 (25 versus 365 patients; P = 0.332) and Niche 13 (29 versus 361 patients; P = 0.501) were not statistically significant in the validation cohort. These findings identified NK-cell-associated Niche 14 and B-cell-associated Niche 27 as reproducible prognostic niche in stage III CRC, motivating further investigation of their biological characteristics and spatial organization.

### 6. Survival-associated niches exhibit distinct biological contexts

To characterize niches with reproducible survival associations, we examined their protein expression, cellular composition, tissue distribution, and histological morphology using CODEX spatial proteomics and matched H&E images (Fig. 6). Comparisons were performed among niches within the same broad cellular class, followed by assessment of their compartment-specific prognostic associations across independent clinical cohorts. Cell types were annotated as described in Methods, and histological tissue classes were assigned using a DenseNet^54^ model trained on NCT-CRC-HE-100K^55^.

**Figure 6.**
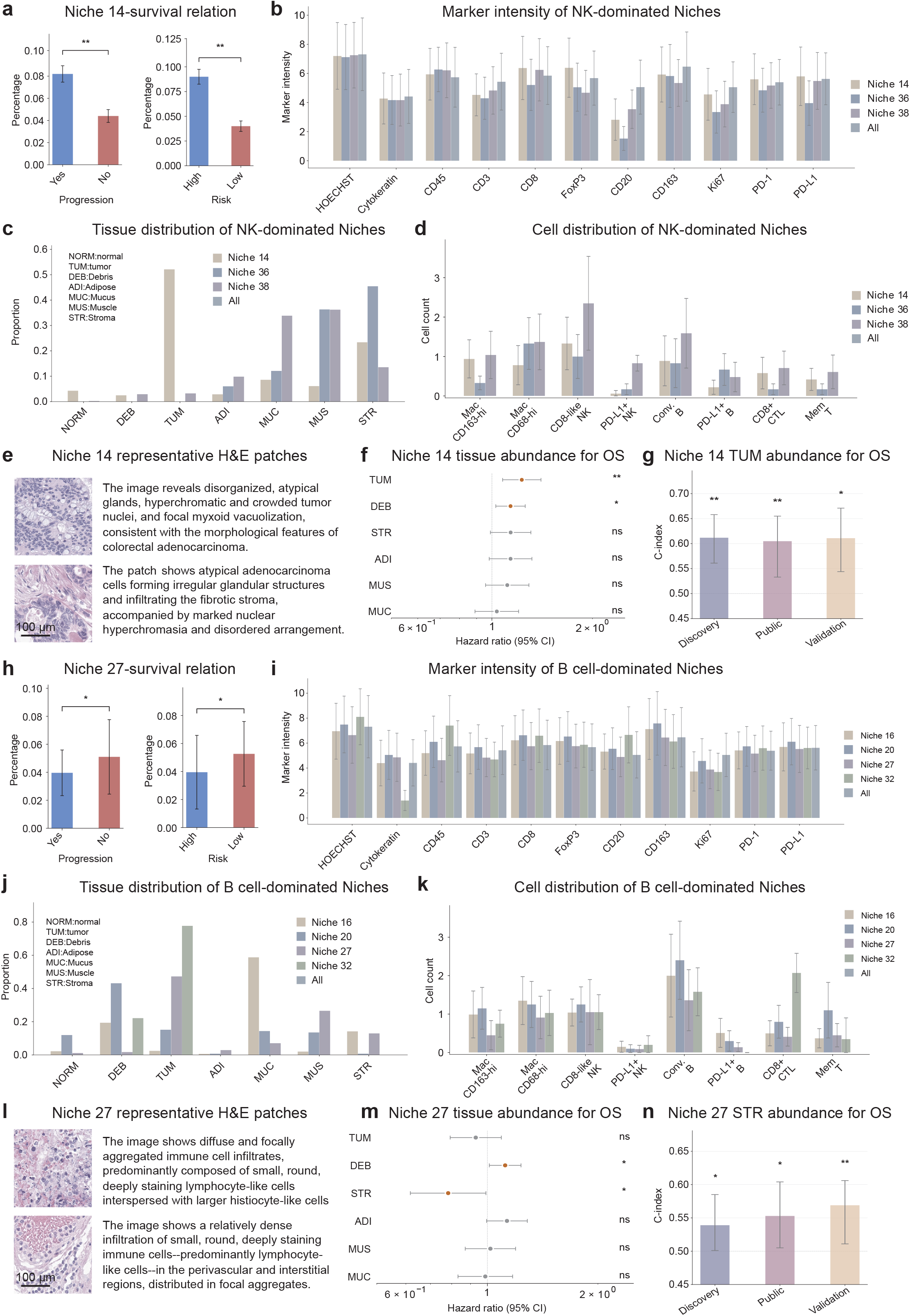
CIPHER-identified niches define tissue-context-dependent prognostic ecosystems in colorectal cancer. **a,** Relative abundance of Niche 14 according to progression status and risk status (high or low) in the paired spatial proteomics data. **b,** Protein-marker intensities in Niche 14 and the related NK-cell-associated Niches 36 and 38, compared with all analyzed patches. **c,** Histological tissue-class composition of Niche 14 and the related niches. **d,** Mean counts of annotated cell types per patch assigned to the same niches. **e,** Representative H&E patches assigned to Niche 14, showing disorganized atypical glands, crowded hyperchromatic tumor nuclei, irregular glandular structures extending into fibrotic stroma and focal myxoid or vacuolated regions. **f,** Tissue-class-specific associations between standardized Niche 14 abundance and OS. Points show HRs per one-s.d. increase in niche abundance; horizontal lines show 95% CIs. **g,** Prognostic discrimination of tumor-restricted Niche 14 abundance in the discovery, public external and independent stage III validation cohorts. Bars show C-indices with 95% CIs. **h,** Relative abundance of Niche 27 according to progression status and risk status (high or low) in the paired spatial proteomics data. **i,** Protein-marker intensities in Niche 27 and the related B-cell-associated Niches 16, 20 and 32, compared with all analyzed patches. **j,** Histological tissue-class composition of Niche 27 and the related niches. **k,** Mean counts of annotated cell types per patch assigned to the same niches. **l,** Representative H&E patches assigned to Niche 27, showing diffuse or focal aggregates of small lymphocyte-like cells in perivascular and interstitial regions, interspersed with larger histiocyte-like cells. **m,** Tissue-class-specific associations between standardized Niche 27 abundance and OS. Points show HRs per one-s.d. increase in niche abundance; horizontal lines show 95% CIs. **n,** Prognostic discrimination of stromal-restricted Niche 27 abundance in the discovery, public external and independent stage III validation cohorts. Bars show C-indices with 95% CIs. Comparisons in **a,h** used two-sided Mann–Whitney U-tests. Bars and error bars in **a,b,d,h,i,k** show mean and s.d., respectively. P values accompanying the Cox-model analyses in **f,g,m,n** were obtained using two-sided Wald tests. *P < 0.05; **P < 0.01; ns, not significant. ADI, adipose tissue; CI, confidence interval; CTL, cytotoxic T lymphocyte; DEB, debris or necrosis; HR, hazard ratio; Mac, macrophage; Mem T, memory T cell; MUC, mucus; MUS, smooth muscle; NK, natural killer; NORM, normal colorectal mucosa; OS, overall survival; STR, cancer-associated stroma; TUM, tumor epithelium.

Niche 14 was enriched in patients with disease progression and those in higher-risk groups (Fig. 6a). Although Niche 14 shared similar protein expression profiles with other NK-cell-associated niches (Niches 36 and 38), their tissue distributions differed markedly (Fig. 3c; Fig. 6b,c). More than 51% of Niche 14 patches were located in tumor regions, whereas Niches 36 and 38 were predominantly associated with stromal and muscular regions (Fig. 6c). Niche 14 contained macrophages, NK-like cells, B cells and T cells (Fig. 6d), while corresponding H&E images revealed disorganized atypical glands, hyperchromatic tumor nuclei and irregular glandular structures extending into fibrotic stroma (Fig. 6e). These findings characterize Niche 14 as a mixed immune ecosystem preferentially associated with tumor-rich, histologically disorganized regions.

We next assessed whether the adverse prognostic association of Niche 14 varied across histological tissue compartments (Methods). Higher Niche 14 abundance within tumor regions was associated with shorter overall survival (OS; HR, 1.23; 95% CI, 1.08–1.40; P = 0.002), with a similar association observed in debris regions but not in other tissue classes (Fig. 6f). The adverse association of tumor-restricted Niche 14 abundance was consistently observed in the discovery, public external and independent stage III validation cohorts, with C-indices of 0.612 (95% CI, 0.561–0.658; Wald P = 0.004), 0.605 (95% CI, 0.533–0.655; Wald P = 0.005) and 0.611 (95% CI, 0.544–0.671; Wald P = 0.011), respectively (Fig. 6g).

In contrast to Niche 14, Niche 27 was enriched in patients without disease progression and those in lower-risk groups (Fig. 6h). Although sharing similar protein expression profiles with other B-cell-associated niches (Niches 16, 20 and 32), Niche 27 exhibited distinct tissue distributions, occurring most frequently in tumor regions, followed by muscular and stromal regions (Fig. 3c; Fig. 6i,j). It contained B cells, macrophages, NK-like cells, cytotoxic T cells and memory-like T cells, with corresponding H&E images showing lymphocyte-rich infiltrates and histiocyte-like cells forming perivascular and interstitial aggregates (Fig. 6k,l). These features characterize Niche 27 as a B-cell-associated mixed immune ecosystem spanning multiple histological compartments.

Despite its predominant localization in tumor regions, Niche 27 showed a significant favorable prognostic association only within the stromal compartment (HR, 0.782; 95% CI, 0.617–0.991; P = 0.042; Fig. 6m). No significant association was detected in tumor regions, whereas an adverse association was observed in debris regions. Stromal-restricted Niche 27 abundance was consistently associated with longer OS across the discovery, public external and independent stage III validation cohorts, with C-indices of 0.539 (95% CI, 0.501–0.585), 0.553 (95% CI, 0.505–0.604) and 0.569 (95% CI, 0.511–0.606), respectively (Wald P =

0.040, 0.032 and 0.010; Fig. 6n). These results underscore the importance of tissue compartment in the prognostic interpretation of molecularly defined niches.

Together, these findings revealed two distinct, histologically interpretable prognostic patterns in stage III CRC: tumor-localized NK-cell-associated Niche 14 and stromal-localized B-cell-associated Niche 27. These associations were reproducible across independent cohorts, highlighting the importance of tissue context in the prognostic interpretation of molecularly defined niches. We therefore further investigated whether the high-order spatial organization features could provide additional prognostic information beyond their compartment-specific abundance.

### 7. Spatial organization of prognostic niches enhances risk stratification in stage III colorectal cancer

Given the tissue-class-specific prognostic associations of Niches 14 and 27, we hypothesized that their local tissue organization could provide prognostic information beyond niche abundance alone. We integrated CIPHER-HE niche maps with histological tissue classifications to derive 384 niche-centered features capturing niche abundance, density, spatial distribution, tissue contacts, neighborhood composition, and neighborhood enrichment (Fig. 7a; Methods; Supplementary Table 15). These features were screened for associations with OS in the XHCSU discovery cohort.

**Figure 7.**
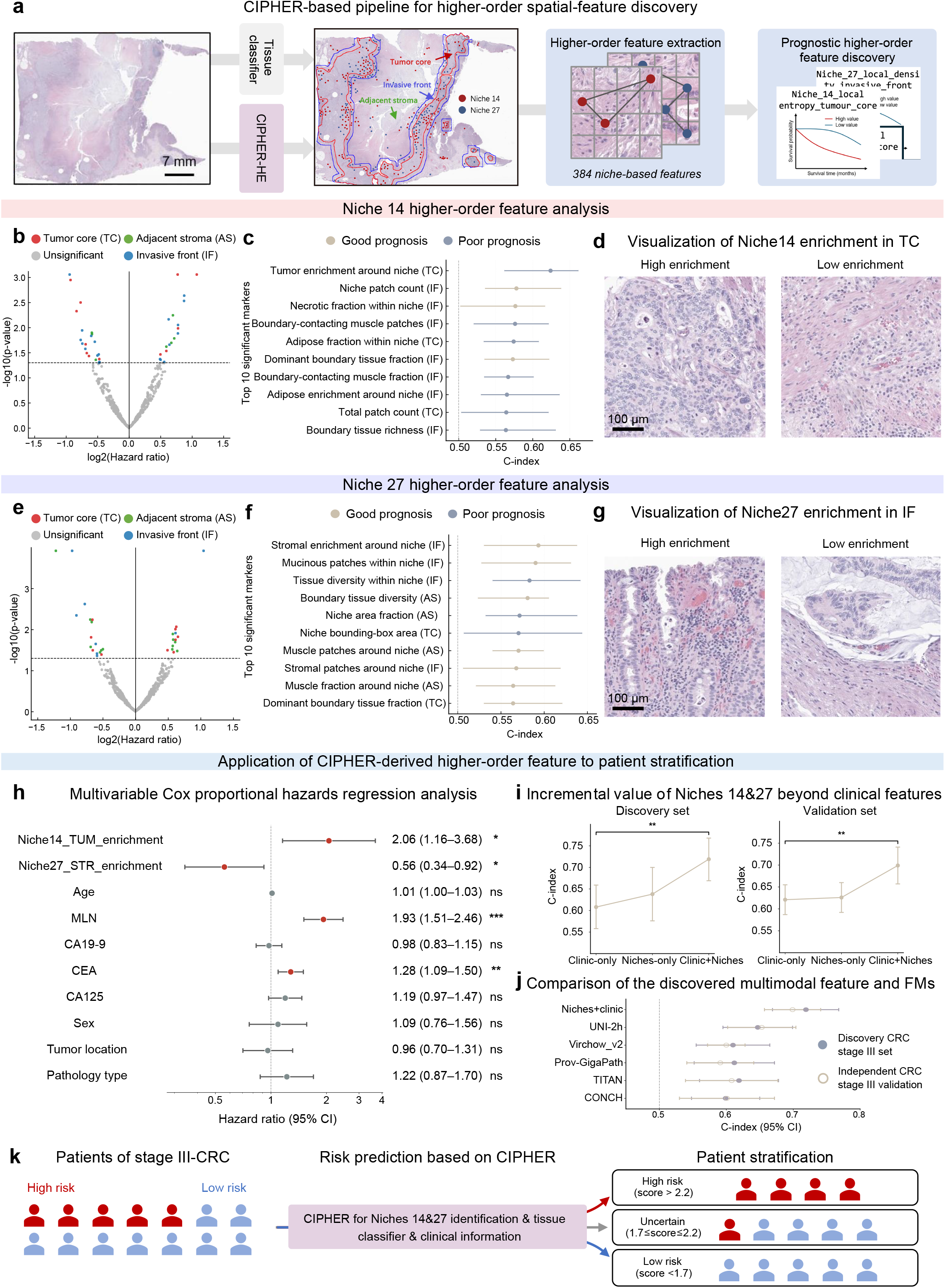
CIPHER-derived higher-order spatial features refine prognostic stratification in stage III colorectal cancer. **a,** Workflow for higher-order spatial-feature discovery. H&E WSIs were analyzed using CIPHER-HE and a tissue classifier to map the two survival-associated niches across the tumor core, invasive front and adjacent stroma. A total of 384 niche-centered features describing regional abundance, local density, spatial distribution, tissue contacts, neighborhood composition and neighborhood enrichment were extracted and screened for associations with OS. **b,** Higher-order spatial-feature screen for Niche 14. Colors indicate the anatomical region; nonsignificant features are shown in gray. **c,** C-indices and 95% CIs for the ten leading significant Niche 14-derived features in the discovery cohort. Colors denote associations with longer or shorter survival. **d,** Representative H&E regions with high or low tumor-tissue enrichment in Niche 14-centered neighborhoods within the tumor core. **e,** Higher-order spatial-feature screen for Niche 27, displayed as in **b**. **f,** C-indices and 95% CIs for the ten leading significant Niche 27-derived features in the discovery cohort. **g,** Representative H&E regions with high or low stromal-tissue enrichment in Niche 27-centered neighborhoods at the invasive front. **h,** Multivariable Cox proportional-hazards analysis incorporating tumor enrichment around Niche 14 within the tumor core, stromal enrichment around Niche 27 at the invasive front and prespecified clinicopathological variables. Points show adjusted HRs and horizontal lines show 95% CIs; HRs for continuous predictors are reported per one-s.d. increase. **i,** Incremental prognostic value of the two selected spatial features beyond clinicopathological variables in the discovery cohort (n = 930) and independent YCH validation cohort (n = 390). C-indices and 95% CIs are shown for the clinic-only, spatial-feature-only and combined models; significance brackets compare the clinic-only and combined models. Model differences were evaluated using paired patient-level bootstrap resampling. **j,** Comparison of the combined CIPHER-derived model with pathology foundation model-based approaches in the stage III discovery and independent validation cohorts. Points show C-indices and horizontal lines show 95% CIs. **k,** Patient stratification using the CIPHER-derived relative-hazard score, which incorporated the two higher-order spatial features and clinicopathological variables. Patients with scores greater than 2.20 were classified as high risk, those with scores below 1.70 were classified as low risk and those with intermediate scores were assigned to an uncertain-risk group. P values in the feature screens in **b,e** and the multivariable Cox model in **h** were obtained using two-sided Wald tests. *P < 0.05; **P < 0.01; ***P < 0.001; ns, not significant. AS, adjacent stroma; CA19-9, carbohydrate antigen 19-9; CA125, carbohydrate antigen 125; CEA, carcinoembryonic antigen; CI, confidence interval; HR, hazard ratio; IF, invasive front; MLN, metastatic lymph nodes; OS, overall survival; TC, tumor core; WSI, whole-slide image.

Among Niche 14-associated features, tumor enrichment in Niche 14-centered neighborhoods within the tumor core (TC), relative to the overall tumor fraction in the TC, showed the strongest prognostic discrimination (Fig. 7b,c; Supplementary Fig. 10a). Greater tumor enrichment was associated with shorter OS (C-index, 0.624; 95% CI, 0.564–0.684). Representative high-enrichment regions exhibited densely packed, irregular tumor glands, whereas low-enrichment regions showed greater stromal separation (Fig. 7d). These findings identified a histologically interpretable high-risk spatial pattern characterized by NK-cell-associated Niche 14 embedded within tumor-dense regions of the TC. Although newly identified by CIPHER, this ecosystem reinforces the cross-cancer principle that immune communities’ prognostic significance depends on their spatial relationship to tumor architecture^56,57^.

Among Niche 27-associated features, stromal enrichment in Niche 27-centered neighborhoods at the invasive front (IF), relative to the overall stromal fraction in the IF, showed the strongest prognostic discrimination (Fig. 7e,f; Supplementary Fig. 10b). Greater stromal enrichment was associated with longer overall survival (OS; C-index, 0.593; 95% CI, 0.530–0.656). Representative high-enrichment regions exhibited prominent inflammatory cell infiltration in the stroma surrounding tumor glands (Fig. 7g). These findings identified a histologically interpretable, favorable prognostic pattern characterized by B-cell-associated Niche 27 within an inflamed stromal environment at the IF. This finding is consistent with previous observations linking spatially organized, B-cell-rich immune communities to favorable outcomes in melanoma and sarcoma^58,59^.

To assess whether these spatial features provided prognostic information independent of established clinical risk factors, we fitted a multivariable Cox model incorporating both features alongside age, sex, metastatic lymph node burden, tumor location, pathological type, CEA, CA19-9 and CA125. Each one-standard-deviation increase in tumor enrichment around Niche 14 within the tumor core (TC) was independently associated with shorter overall survival (OS; adjusted HR, 2.06; 95% CI, 1.16–3.68; P = 0.014), whereas stromal enrichment around Niche 27 at the invasive front (IF) was associated with longer OS (adjusted HR, 0.56; 95% CI, 0.34–0.92; P = 0.021; Fig. 7h).

Adding both spatial features to the clinicopathological model improved the C-index from 0.608 to 0.719 in the discovery cohort (n = 930; ΔC-index, 0.111; P < 0.01). This improvement was independently validated in the YCH cohort (n = 390), where the C-index increased from 0.621 to 0.699 (ΔC-index, 0.078; P < 0.01), using the feature definitions, preprocessing parameters and model coefficients established in the discovery cohort without modification (Fig. 7i). These results demonstrate that H&E-derived spatial ecosystem features provide prognostic information beyond conventional clinicopathological variables without requiring spatial proteomic measurements at inference.

Together, these findings identify two complementary, histologically interpretable prognostic patterns in stage III CRC: tumor enrichment surrounding NK-cell-associated Niche 14 at the TC was associated with adverse outcomes, whereas stromal enrichment surrounding B-cell-associated Niche 27 at the IF was associated with favorable outcomes. Their independent associations and incremental predictive value across cohorts highlight the potential of spatial ecosystem organization to improve risk stratification from routine histopathology.

## Discussion

Here we present CIPHER, a computational framework that transfers spatial proteomic knowledge to routine histopathology to characterize clinically relevant tissue ecosystems at population scale. CIPHER-SP integrated CODEX and ORION across distinct protein panels and experimental conditions, outperforming the evaluated spatial proteomics representation-learning methods in cross-platform integration while accurately imputing platform-specific proteins. The integrated representation resolved 40 molecularly distinct niches without cell-type annotations. CIPHER-HE then aligned these protein-derived representations with H&E images to retrieve niche identities directly, thereby bypassing virtual staining and downstream cell phenotyping. This transfer preserved spatial niche organization, outperformed the evaluated pathology foundation models in niche retrieval and survival prediction, and enabled the analysis of 4,285 whole-slide images from 4,013 patients. In stage III CRC, CIPHER identified an NK-cell-associated mixed immune niche linked to shorter OS and a B-cell-associated ecosystem linked to longer OS, both reproduced in an independent validation cohort.

Beyond identifying survival-associated niches, CIPHER resolved the tissue contexts that shaped their prognostic relevance. Niches with similar cellular compositions showed distinct histological distributions, and the compartments carrying prognostic information did not always coincide with their predominant locations. For example, although Niche 27 occurred most frequently in tumor regions, its favorable prognostic association was localized to the stroma. By distinguishing the tissue-class composition of each niche from its tissue-class-specific abundance and further quantifying niche-centered neighborhood enrichment, CIPHER separated ecosystem identity from histological localization and surrounding tissue architecture. The stage III CRC analyses showed that prognosis depended not only on which protein-defined niches were present but also on where they occurred and how they were organized relative to tumor and tumor-related stromal tissue. This framework provides a histologically interpretable approach for incorporating spatial ecosystem organization into H&E-based risk assessment.

Several limitations should be considered. First, the spatial proteomic reference was derived from two platforms and 75 patients, which may limit the biological diversity captured by the niche taxonomy. Second, although H&E-based niche inference showed agreement with protein-defined maps in the evaluation, large-scale molecular validation was not possible because the clinical cohorts lacked matched spatial proteomics. Third, the retrospective cohort design precluded the evaluation of treatment-specific effects. Future studies should expand the reference atlas across platforms, institutions and patient populations and validate CIPHER-assigned niches at scale using matched spatial proteomics or orthogonal molecular assays. Prospective multicenter cohorts should test robustness to variations in tissue processing, staining and scanning in routine clinical workflows. Overall, CIPHER establishes a general framework for scaling spatial proteomic knowledge through routine histopathology, transforming H&E images into population-level maps of protein-defined tissue ecosystems and revealing clinically relevant spatial organization.

## Methods

### 1. Study design and cohorts

This study included two paired spatial proteomics–histopathology datasets for model development and evaluation and four histopathology-only cohorts for survival prediction and tissue ecosystem analyses. Across these datasets, 4,088 patients were included (Fig. 1a; Supplementary Fig. 1; Supplementary Tables 1 and 2).

### Paired spatial proteomics–histopathology datasets

The paired spatial proteomics–histopathology datasets comprised 140 formalin-fixed, paraffin-embedded (FFPE) colorectal cancer (CRC) tissue microarray (TMA) cores from 35 patients profiled by CODEX^18^ and 41 whole-tissue sections from 40 patients profiled by ORION^33^. CODEX and ORION measured 56 and 17 protein markers, respectively, and both platforms included a Hoechst nuclear-staining channel (Supplementary Table 1). The panels shared 15 protein markers; 41 markers were specific to CODEX and two were specific to ORION. Each spatial proteomics image was paired with a spatially registered H&E image.

Thirty patients from each dataset were allocated to model training. The remaining 20 CODEX TMA cores from five patients and 11 ORION whole-tissue sections from ten patients were reserved for held-out evaluation. Data were partitioned at the patient level before patch extraction, with all specimens from the same patient assigned to the same partition.

### Histopathology-only cohorts

The histopathology-only cohorts comprised 4,285 H&E whole-slide images (WSIs) from 4,013 patients (Supplementary Table 2). The internal Xiangya Hospital of Central South University (XHCSU) cohort included one WSI from each of 2,897 patients and was divided into training (n = 1,448), validation (n = 290) and held-out test (n = 1,159) sets. The public external cohorts contributed 998 WSIs from 726 patients, including 620 patients from TCGA-CRC^60^ and 106 patients from CPTAC-CRC^61^. The independent Yunnan Cancer Hospital (YCH) cohort comprised one WSI from each of 390 patients with stage III CRC. For both the XHCSU and YCH cohorts, H&E-stained WSIs were derived from surgically resected, treatment-naïve primary CRC specimens. Follow-up data spanned 2010–2025 for XHCSU and YCH.

All 930 patients with stage III CRC in XHCSU formed the discovery cohort for analyses of ecosystem composition and spatial biomarkers. The 390 patients with stage III CRC in YCH formed the independent validation cohort. The public external cohorts were also used to evaluate the cross-cohort consistency of the prognostic associations of tissue-class-restricted niche abundances. These ecosystem analyses were conducted separately from the benchmarking of survival models based on patch representations.

Available clinicopathological variables included age, sex, tumor location, pathological stage, pathological type, metastatic lymph node burden, and serum carcinoembryonic antigen (CEA), carbohydrate antigen 19-9 (CA19-9) and carbohydrate antigen 125 (CA125) levels. Overall survival (OS) was defined as the interval from surgery to death from any cause. Patients who remained alive were censored at the date of their last follow-up.

The retrospective study was approved by the institutional review boards of XHCSU (ethics approval no. 2022020062) and YCH (ethics approval no. 2025-KLS154). The requirement for written informed consent was waived because the study used retrospective, de-identified clinical data. All procedures conformed to the Declaration of Helsinki and applicable institutional requirements.

### 2. Image preprocessing and quality control

#### Spatial proteomics and H&E images

Processed CODEX and ORION images, together with their corresponding spatially registered hematoxylin and eosin (H&E) images, were obtained from the original data providers. Tissue-containing regions and imaging artifacts were identified using TRIDENT^62^, and 224 × 224-pixel H&E patches were extracted at 20× magnification. The corresponding physical fields of view were extracted from the registered spatial proteomics images to generate matched H&E–proteomics patch pairs. Patch pairs flagged by TRIDENT as containing substantial background, tissue detachment, blur, tissue folds or staining artifacts were excluded.

For each spatial protein image and channel, raw pixel intensities were clipped to the 2nd and 98th percentiles calculated from that image:

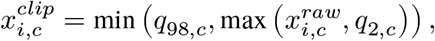

where 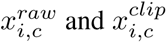 denote the raw and clipped intensities, respectively, at pixel *i* in channel *c*, and *q*_2,c_ and *q*_98,c_ denote the image-specific 2nd and 98th percentile bounds for channel *c*. The clipped intensities were then log-transformed and standardized:

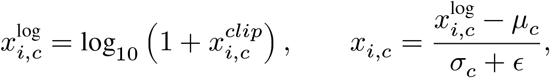

where 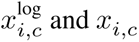 and *x*_i,c_ denote the log-transformed and standardized intensities, respectively. For each channel, *μ*_c_ and *σ*_c_ denote the mean and standard deviation of the log-transformed intensities estimated by pooling all relevant training patches across platforms. For platform-specific channels, these statistics were estimated from the training patches in which the corresponding channel was measured. The constant *ϵ* = 0.01 was added for numerical stability. The same training-derived standardization parameters were applied to the held-out samples.

### Histopathology-only cohorts

WSIs from XHCSU, TCGA-CRC, CPTAC-CRC and YCH were processed using TRIDENT^62^. Non-overlapping 224×224-pixel patches were extracted from tissue-containing regions at 20× magnification. Patches with less than 90% tissue coverage according to the TRIDENT-derived tissue masks, or patches flagged by TRIDENT as containing substantial imaging artifacts, were excluded.

De-identified patient identifiers, slide identifiers and patch coordinates were retained throughout preprocessing. All slides from the same patient were assigned to the same data partition. Patch-level predictions were mapped back to their original WSI coordinates. For patient-level ecosystem analyses, niche-assigned patch counts were summed across all slides from each patient.

### 3. Overview of CIPHER

Cross-Panel Integration of Proteomics for Histopathology-based Ecosystem Representation (CIPHER) comprises two sequentially trained modules: CIPHER-SP and CIPHER-HE. CIPHER-SP learns a shared spatial proteomics representation from the 15 protein markers shared between CODEX and ORION, together with the Hoechst channel (Fig. 1b; Supplementary Fig. 1f). It uses a shared protein encoder and a shared decoder spanning the union of the CODEX and ORION protein panels. Reconstruction supervision is restricted to the channels experimentally measured by the corresponding platform. Channel-reconstruction, spatial-reconstruction and domain-adversarial objectives jointly encourage the model to preserve molecular information while reducing platform-associated variation. Joint clustering of the resulting patch-level representations defines protein-derived tissue states, hereafter referred to as protein-defined tissue niches.

CIPHER-HE subsequently aligns H&E representations with their spatially matched proteomics representations through contrastive learning (Fig. 1c). The pretrained CIPHER-SP encoder remains frozen during cross-modal training and provides the reference proteomic representation for each registered patch pair. After training, CIPHER-HE maps H&E patches into the aligned representation space. Each H&E patch is assigned a protein-defined niche label by majority voting among its ten nearest proteomics-reference neighbors in the aligned embedding space.

### 4. Development of CIPHER-SP

#### Shared protein encoder and union-panel decoder

Let *X*^(*p*)^ ∈ ℝ^*C*_*p*_×224×224^ denote a spatial proteomics patch from platform *p*, where *p* ∈ {*CODEX*, *ORION*} and *C*_*p*_ is the number of channels measured by that platform. CODEX contained 57 channels and ORION contained 18 channels, including Hoechst in both cases (Supplementary Fig. 1f). The 15 shared protein-marker channels and Hoechst were selected and reordered according to a fixed channel order:

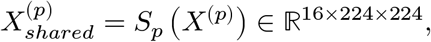

where *S*_*p*_ denotes the platform-specific channel-selection and reordering operator, and 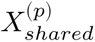 is the resulting 16-channel encoder input.

Each input patch was divided into non-overlapping 16 × 16-pixel spatial tokens, producing a 14 × 14 grid of 196 tokens. Each token contained all 16 input channels and was flattened into a 4,096-dimensional vector. The flattened tokens were linearly projected into 1,024-dimensional embeddings and combined with positional embeddings (Supplementary Fig. 2a).

During training, 75% of the spatial tokens were randomly masked, leaving 49 visible tokens. The shared protein encoder used a Vision Transformer Large^63^ (ViT-L/16) configuration comprising 24 Transformer blocks, 16 attention heads and a multilayer perceptron expansion ratio of four.

CIPHER-SP decoder was applied to representations from both platforms. The decoder reconstructed the union of the CODEX and ORION panels, comprising 59 channels in total. It contained eight Transformer blocks with a 512-dimensional embedding, 16 attention heads and a multilayer perceptron expansion ratio of four. Visible encoder representations were combined with learnable mask tokens before decoding. Although the decoder predicted the complete union panel for every input patch, reconstruction supervision was restricted to channels experimentally measured by the corresponding platform. Thus, 57 channels were supervised for CODEX patches and 18 channels were supervised for ORION patches.

#### Reconstruction and domain-adversarial objectives

Spatial reconstruction^40^ was optimized using the mean absolute error over the masked spatial tokens and the 16 shared input channels:

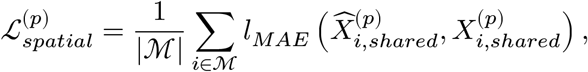

Where *M* denotes the set of masked spatial tokens, *i* indexes tokens, 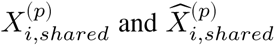 denote the measured and reconstructed shared-channel values, respectively, and *l_MAE_* denotes the mean absolute error across all elements of a token.

Complete-panel reconstruction was optimized over all spatial tokens and all channels measured by the corresponding platform:

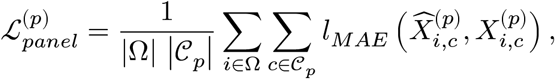

Where Ω denotes the complete set of spatial tokens, *C_p_* denotes the subset of union-panel channels measured by platform *p*, and 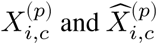 denote the measured and reconstructed values, respectively, for channel *c* in token *i*. Predictions for channels not measured by platform *p* were excluded from the reconstruction loss. Both reconstruction losses were averaged across patches in each minibatch.

To reduce platform-associated variation, the encoder representations of the visible tokens were mean-pooled:

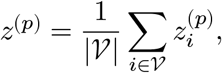

Where *V* denotes the set of visible tokens, z^(p)^_i_ denotes the encoder representation of token i, and *z^(p)^* is the resulting 1,024-dimensional patch representation. This representation was passed through a gradient-reversal layer^64^ and then into a platform discriminator with a hidden dimension of 512 and a dropout probability of 0.1.

The discriminator was trained using binary cross-entropy:

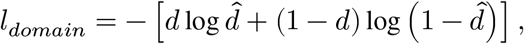

Where *d* ∈ {0,1} is the platform label and *d̂* is the predicted probability. The domain-adversarial loss, ℒ*_domain_*, was obtained by averaging this loss across the minibatch.

The gradient-reversal layer acted as the identity during the forward pass and multiplied gradients propagated to the encoder by −*γ_e_*, where

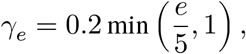

and e denotes the training epoch. Thus, the gradient-reversal coefficient increased linearly from 0 to 0.2 during the first five epochs and remained at 0.2 thereafter.

The total CIPHER-SP training objective was

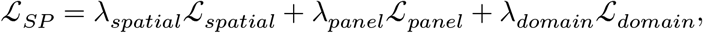

Where λ_spatial_ = 1.0, λ_panel_ = 1.0 and λ_domain_ = 0.1. Through gradient reversal, the discriminator was optimized to distinguish the two platforms, whereas the encoder was optimized to reduce platform-predictive information in the learned representation.

### CIPHER-SP training implementation

CIPHER-SP was trained for 50 epochs with a total batch size of 128 patches using AdamW optimizer^65^, a learning rate of 1 × 10^−4^ and a weight decay of 0.05. Balanced sampling was used to limit imbalance between the contributions of CODEX and ORION patches.

Spatial augmentation consisted of random resized cropping with a scale range of 0.5–1.0, followed by resizing to 224 × 224 pixels. Channel-intensity augmentation was applied after intensity standardization:

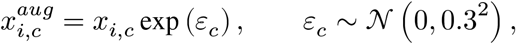

where 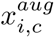 denotes the augmented intensity and ε_c_ is a channel-specific Gaussian perturbation sampled independently for each training patch x_i,c_. Within a patch, the same sampled perturbation was applied to all pixels in the corresponding channel. The checkpoint from the final training epoch was used for downstream analyses. Training was performed using two NVIDIA GeForce RTX 4090 GPUs.

### CIPHER-SP inference and representation extraction

During inference, the same image preprocessing, channel selection and channel ordering used during training were applied to each spatial proteomics patch. Only the 15 shared protein-marker channels and the Hoechst channel were provided as input. Spatial masking, random cropping and channel-intensity augmentation were disabled, allowing the encoder to process all 196 spatial tokens.

For protein reconstruction/imputation, the complete set of encoder tokens was passed to the shared decoder without inserting mask tokens. The decoder predicted all 59 channels in the union of the CODEX and ORION panels, including Hoechst. The token-level predictions were reassembled into a 59 × 224 × 224 reconstructed image.

For representation extraction, the output tokens from the shared protein encoder were mean-pooled:

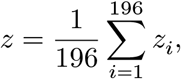

where z_i_ denotes the 1,024-dimensional encoder representation of spatial token i, and z is the resulting patch-level representation. These representations were used for cross-platform integration analysis, joint niche definition and subsequent cross-modal alignment with H&E images. The decoder and platform discriminator were not required when extracting patch representations.

## 5. Evaluation of cross-panel integration and protein reconstruction

### Cross-platform integration benchmarks

Cross-platform integration was evaluated using patch representations extracted from 20 held-out CODEX TMA cores from five patients and 11 held-out ORION whole-tissue sections from ten patients. CIPHER-SP was compared with VirTues^26^, KRONOS^27^ and a mean-intensity baseline using the same held-out patches. All methods received the same 15 shared markers and Hoechst as input (Fig. 2a-c).

For the mean-intensity baseline, each patch was represented by a 16-dimensional vector containing the spatial mean intensity of each input channel. VirTues and KRONOS representations were extracted using their released pretrained weights and corresponding implementations. The Hoechst channel was represented according to the nuclear-marker encoding scheme prescribed by each model.

### Platform-mixing metrics

Platform mixing was quantified in the original representation space of each method using four complementary metrics: normalized integration local inverse Simpson’s index^42,43^ (iLISI), the *k*-nearest-neighbor batch-effect test^44^ (kBET), reversed principal-component regression for batch^44^ (R-PCR-batch) and normalized batch entropy^45^ (B-Entropy). The overall integration score was calculated as their unweighted arithmetic mean. All metrics were oriented such that higher values indicated better mixing between CODEX and ORION, details are in Supplementary Notes 1.

### Protein imputation evaluation

Protein imputation was evaluated for the 41 CODEX-specific and two ORION-specific protein markers that were experimentally measured by the corresponding platform but excluded from the CIPHER-SP encoder input (Fig. 2d; Supplementary Fig. 3). For each patch, measured and reconstructed marker expression was summarized by spatially averaging the pixel intensities across the complete 224 × 224-pixel field of view.

For each held-out specimen and each marker, reconstruction accuracy was quantified as the Pearson correlation between measured and reconstructed mean intensities across all patches from that specimen:

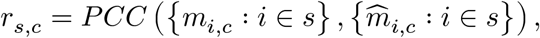

where r_s,c_ denotes the patch-level correlation for marker *c* within specimen s, calculated across patches *i*; *m_i_*_,*c*_ and *m̂*_*i*,*c*_ are the measured and reconstructed mean intensities, respectively, of marker *c* in patch *i*.

For each marker, performance was summarized as the mean and standard deviation of the specimen-level correlation coefficients, with equal weighting of specimens. Platform-level performance was calculated as the unweighted mean of the marker-level mean correlations across the 41 CODEX-specific or 2 ORION-specific proteins. Representative measured and reconstructed marker maps were additionally examined to assess whether the predicted images preserved the spatial distributions of the experimentally measured signals.

## 6. Evaluation of virtual protein methods and downstream cell phenotyping

Having established a learned representation space for multiplexed protein expression with CIPHER-SP, we next asked whether protein maps reconstructed from H&E images using existing virtual-staining methods retained sufficient molecular information (Fig. 2e–i; Supplementary Fig. 4). The evaluation used 20 held-out CODEX TMA cores from five patients for which spatially co-registered H&E and experimentally measured CODEX images were available. ROSIE^28^, GigaTIME^31^ and GigaTIME-Flash^47^ were evaluated using their publicly released pretrained checkpoints and official implementations (Supplementary Notes 2). None of the three models was retrained or fine-tuned using the CODEX specimens evaluated in this study. Predicted protein maps were compared with the corresponding experimentally measured CODEX maps at both the single-cell and image-patch levels.

### Cell-level protein reconstruction

For cell-level evaluation, a single set of cellular instance-segmentation masks was generated from the experimentally measured CODEX images using Cellpose^66^ and then applied identically to the predicted and measured protein maps. Marker intensities were extracted within each segmented instance to generate a cell-level marker-intensity vector. Cells were matched using their segmentation-derived instance labels, and the labels and their ordering were required to be identical between the predicted and measured intensity tables. Thus, each predicted cell-level marker-intensity vector was paired with an experimentally measured CODEX vector derived from exactly the same segmented cell.

Pearson correlation coefficients (PCCs), Spearman correlation coefficients (SPCCs) and areas under the precision–recall curve (AUPRCs) were calculated separately for each TMA and each canonical marker shared between the corresponding virtual-staining model and the experimentally measured CODEX panel. PCC and SPCC were calculated across the paired cells within each TMA. Details are in Supplementary Notes 2.

### Downstream cell phenotyping

Following Cellpose-based segmentation, Astir^67^ was used for probabilistic cell-type assignment from the cell-level marker-intensity vectors. Astir was not used for cell segmentation. For each TMA, an Astir cell-type model was fitted once using only the marker-intensity vectors extracted from the experimentally measured CODEX maps and a predefined marker-to-cell-type mapping. The mapping comprised CD3, CD4 and CD8 for T cells; CD20 for B cells; CD68 and CD11c for myeloid cells; and cytokeratin for tumor cells. These seven markers were measured in the CODEX data and reconstructed by all three virtual-staining methods.

The fitted Astir type-recognition network was subsequently applied to the spatially matched cell-level marker-intensity vectors extracted from the virtual protein maps generated by ROSIE, GigaTIME and GigaTIME-Flash. The marker order and normalization parameters derived from the experimentally measured CODEX vectors were retained unchanged. Thus, the measured and reconstructed marker-intensity vectors from each TMA were evaluated using the same fitted Astir model.

Astir generated an assignment probability for each candidate cell type. A cell was assigned to its most probable type only when the corresponding probability exceeded 0.70; otherwise, it was assigned as Unknown. Assignments labeled as Other or Unknown were combined into an “others” class. The resulting broad classes were T cell, B cell, myeloid, tumor and others.

Agreement between cell identities inferred from the reconstructed and experimentally measured protein maps was quantified using the macro-averaged F1 score across the union of cell classes represented in either set of assignments. Class-specific F1 scores were also calculated. Confusion matrices used the Astir assignments obtained from the experimentally measured CODEX marker-intensity vectors as the reference labels and those obtained from the reconstructed marker-intensity vectors as the predicted labels. Matrix entries were normalized within each reference class.

Because the measured and reconstructed marker-intensity vectors were extracted using identical segmentation masks and analyzed using the same TMA-specific Astir model, differences in cell-type assignment reflected the propagation of protein-reconstruction errors rather than differences in cell segmentation, marker definitions or phenotyping procedures.

### Patch-level protein reconstruction

For patch-level evaluation, each complete predicted protein image and its corresponding experimentally measured CODEX image were divided into spatially matched, non-overlapping 224 × 224-pixel patches using identical coordinates. Patches intersecting the right or lower image boundary were retained at their available dimensions. For each patch and marker, mean intensity was calculated across all pixels within the patch. This analysis therefore captured protein signals from both cellular and non-cellular tissue regions.

For each TMA and marker, PCC and SPCC were calculated across corresponding patches using the experimentally measured and predicted mean marker intensities. For patch-level AUPRC evaluation, reference-positive patches were defined separately for each TMA and marker by applying the same robust *z*-score procedure to the experimentally measured patch-level mean intensities. Patches with *z^robust^* > 1 were defined as marker positive. When the median absolute deviation was zero or numerically negligible, median-centered standard-deviation scaling was used instead. The resulting measured binary marker status was used as the reference label, whereas the corresponding predicted mean marker intensity was retained as a continuous prediction score.

All reconstruction metrics were calculated separately for each TMA and marker. Marker-level performance was summarized as the mean and standard deviation across the held-out TMAs, with equal weighting of TMAs. Cell-type F1 scores were summarized in the same manner.

## 7. Definition and biological characterization of protein-defined tissue niches

### Niche definition

The trained CIPHER-SP encoder was first applied to all retained spatial proteomics patches from the training specimens, comprising 120 CODEX TMA cores from 30 patients and 30 ORION whole-tissue sections from 30 patients (Fig. 3; Supplementary Fig. 5). Spatial masking and stochastic augmentation were disabled during representation extraction. For each patch, the encoder representations of all 196 spatial tokens were mean-pooled to obtain a 1,024-dimensional patch representation.

Patch representations from the training CODEX and ORION specimens were concatenated and jointly clustered using k-means in the original 1,024-dimensional representation space. No dimensionality-reduced representation was used for clustering. Candidate cluster numbers ranging from 3 to 130 were evaluated using the elbow method based on within-cluster variation calculated from the training representations. Because no single sharp inflection point was observed, 40 clusters were selected to capture tissue heterogeneity while limiting fragmentation into sparsely represented clusters. The resulting clusters were designated Niches 0–39. UMAP was used solely to visualize the representation space and did not contribute to niche definition.

The choice of cluster number and estimation of the 40 k-means centroids were based exclusively on the training specimens. The held-out specimens did not contribute to CIPHER-SP encoder or decoder optimization, selection of the number of niches or fitting of the k-means model. After the niche taxonomy had been fixed, the trained CIPHER-SP encoder was applied to the 20 held-out CODEX TMA cores from five patients and 11 held-out ORION sections from ten patients using the same deterministic representation-extraction procedure. Each held-out patch was assigned to the niche represented by its nearest fitted k-means centroid in the original 1,024-dimensional representation space.

Accordingly, the held-out retrieval and niche-mapping evaluations assessed transfer to a niche taxonomy defined entirely from the training spatial proteomics specimens. After all held-out patches had been assigned using the fixed taxonomy, patches from both the training and held-out specimens were included in the subsequent post hoc molecular and cellular characterization of the niches.

### Molecular characterization

The 40 niches were characterized post hoc using protein-expression profiles, cellular composition and cell density. These biological annotations were not used during CIPHER-SP training, selection of the cluster number, k-means fitting or held-out niche assignment.

For protein-expression visualization, marker intensities were processed separately for CODEX and ORION to account for their distinct measurement distributions. Within each platform, marker intensities underwent percentile clipping, log transformation and rescaling to the interval [0, 1]. For each niche and marker, the expression profile was summarized by averaging the processed marker intensities across all patches assigned to that niche.

### Cellular characterization

Cell segmentation and annotation were performed after niche definition and did not contribute to representation learning or niche assignment. Provider-supplied cell-segmentation masks were used for ORION, whereas cells in the CODEX images were segmented using Cellpose^66^. The resulting cell masks were mapped to the corresponding spatial proteomics patches using their image coordinates.

Cells were annotated separately for CODEX and ORION using Astir with platform-appropriate marker-to-cell-type mappings. Astir performed probabilistic cell-type assignment using the marker intensities extracted for the segmented cells; it was not used for cell segmentation. The resulting cell-type annotations were subsequently harmonized across platforms into a common set of cell categories.

For niche *k*, the fraction of cells assigned to cell type *t* was calculated as

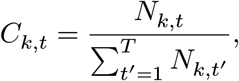

Where *N_k,t_* is the number of annotated cells of type *t* in patches assigned to niche k, and T is the total number of harmonized cell categories. Thus, *C_k,t_* represents the proportion of all annotated cells in niche *k* belonging to cell type *t*. Cell density was calculated for each niche as the mean number of segmented cells per patch assigned to that niche:

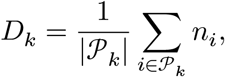

where *P_k_* is the set of patches assigned to niche *k*, and *n_i_* is the number of segmented cells in patch *i*.

Based on their dominant cellular composition, supported by their protein-expression profiles, the 40 niches were grouped into eight broad biological classes: PanCK tumor, stromal cell, macrophage, myeloid lineage, T cell, B cell, NK cell and no dominant lineage. These classes represented broad multicellular tissue states rather than mutually exclusive cell populations; an individual niche could contain multiple cell types.

### Associations with clinicopathological characteristics

For each patient, the relative abundance of niche *k* was calculated as the number of patches assigned to that niche divided by the total number of eligible spatial proteomics patches from that patient. When multiple specimens were available for a patient, patch counts were pooled across specimens.

Associations between patient-level relative niche abundances and clinicopathological or treatment variables were evaluated using two-sided Wilcoxon rank-sum tests for variables with two categories and Kruskal– Wallis^68^ tests for variables with more than two categories. P values were adjusted for multiple testing using the Benjamini–Hochberg procedure^69^.

## 8. Development of CIPHER-HE

### Architecture and cross-modal training

CIPHER-HE was trained using spatially registered H&E– proteomics patch pairs from the training patients (Fig. 1c). The pretrained CIPHER-SP encoder and the training-derived 40-niche taxonomy remained fixed throughout CIPHER-HE training. No patches from held-out patients were used for model optimization.

For each paired proteomics patch *x_i_^P^*, the frozen CIPHER-SP encoder generated a sequence of spatial token representations. These representations were mean-pooled and mapped into the cross-modal embedding space using a trainable linear projection:

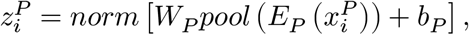

Where E_P_ denotes the frozen CIPHER-SP encoder, *pool* denotes mean pooling across the spatial tokens, *W_P_* and *b_P_* are trainable projection parameters, and *norm* denotes L2 normalization. The resulting *z_i_^P^* is the normalized protein embedding for patch *i*.

The H&E encoder was initialized from UNI-2h^35^. The original UNI-2h backbone parameters were frozen, and low-rank adaptation with rank 16 was used to adapt the encoder to protein-associated histological patterns. For each spatially matched H&E patch *x_i_^H^*, the LoRA^70^-adapted UNI-2h encoder generated a histological representation, which was mapped into the cross-modal embedding space using a trainable linear projection:

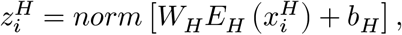

where *E_H_* denotes the LoRA-adapted UNI-2h encoder, and *W_H_* and *b_H_* denote the trainable H&E projection parameters. Cross-modal alignment was optimized using the SigLIP^41^ pairwise sigmoid objective. For a minibatch containing *B* spatially registered H&E–proteomics pairs, the similarity logit between protein patch *i* and H&E patch *j* was

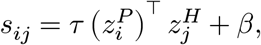

Where τ is a learnable positive logit scale and β is a learnable bias. Spatially matched H&E–proteomics pairs were assigned *y_ij_* = 1, whereas unmatched within-batch pairs were assigned *y_ij_* = −1. The cross-modal alignment loss was

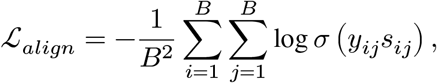

where *σ* denotes the sigmoid function.

CIPHER-HE was trained for 20 epochs using AdamW^65^ with a batch size of 256 registered pairs, an initial learning rate of 1 × 10^−4^ and a weight decay of 0.05. Trainable parameters comprised the LoRA parameters of the H&E encoder, the H&E and protein projection layers, and the SigLIP logit scale and bias. The CIPHER-SP encoder and the original UNI-2h backbone parameters remained frozen. The final-epoch checkpoint was used for all subsequent evaluation and inference.

### Inference and reference-bank construction

During inference, all model parameters were frozen, and stochastic training augmentations were disabled. Each H&E patch was processed independently by the trained H&E encoder to obtain its L2-normalized CIPHER-HE embedding. For spatially paired held-out specimens, the corresponding proteomics patches were additionally processed by the frozen CIPHER-SP encoder and trained protein projection layer to obtain normalized protein embeddings.

The protein-defined niche taxonomy was established exclusively from the training spatial proteomics specimens, as described above. Training-set proteomics patches retained their k-means niche assignments. Proteomics patches from held-out specimens were assigned to the nearest fixed training-derived niche centroid.

Two labeled reference banks were constructed from the training patients. The H&E reference bank contained training-set H&E embeddings paired with the niche labels of their spatially matched proteomics patches:

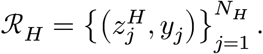

The proteomics reference bank contained the corresponding training-set protein embeddings and their protein-defined niche labels:

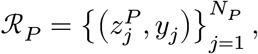

Where y_j_ ∈ {0,…, 39} denotes the protein-defined niche label. Patches from held-out patients were excluded from both reference banks.

### Intra-modal and cross-modal retrieval

Retrieval performance was evaluated using patches from held-out specimens as queries and patches from training patients as references (Fig. 4a-c). Because all embeddings were L2-normalized, reference patches were ranked according to cosine similarity.

For intra-modal H&E-to-H&E retrieval, held-out H&E embeddings were used to query the training-set H&E reference bank ℛ_H_. Each held-out H&E query inherited the fixed protein-defined niche label of its spatially matched held-out proteomics patch. This evaluation was also performed for UNI-2h^35^, CONCH^34^, MUSK^37^ and Virchow v2^49^ using the same held-out queries, training references and protein-derived niche labels.

Cross-modal retrieval was evaluated in both directions. For proteomics-to-H&E retrieval, held-out protein embeddings queried the training-set H&E reference bank ℛ_H_. For H&E-to-proteomics retrieval, held-out H&E embeddings queried the training-set proteomics reference bank ℛ_P_. Because the reference banks contained only training-patient patches, no held-out patient contributed reference embeddings to their own retrieval evaluation.

Retrieval accuracy at rank k was defined according to shared protein-defined niche identity:

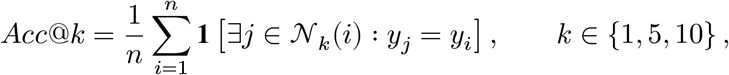

where n is the number of query patches, y_i_ is the protein-defined niche label of query i, y_j_ is the label of reference patch j, 𝒩_k_(i) is the set of the top-k retrieved references for query i, and **1** denotes the indicator function. A query was therefore considered correct when at least one of its top-k retrieved references shared its niche label.

Majority-vote accuracy (MVAcc) at rank ten used the most frequent niche label among the ten nearest references:

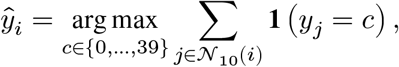

and

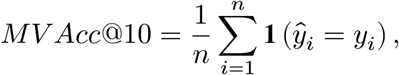

where ŷ_i_ is the majority-vote niche prediction. When multiple niche labels were tied, the label whose highest-ranked reference appeared first in the retrieval list was selected.

Metrics were calculated separately for each held-out specimen. Specimen-level performance was summarized using the unweighted mean and standard deviation across specimens. Proteomics-to-H&E and H&E-to-proteomics retrieval were evaluated separately; bidirectional performance, when reported, was summarized by assigning equal weight to the two retrieval directions.

### H&E-based niche mapping and cross-modal concordance

H&E-based niche mapping used H&E-to-proteomics retrieval because this direction directly transferred the protein-defined niche taxonomy to histology. For each H&E query patch, cosine similarities were calculated against the training-set proteomics reference bank ℛ_P_. The H&E patch was assigned the majority protein-defined niche label among its ten nearest proteomics references:

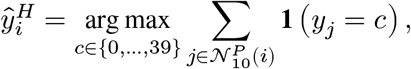

where 𝒩_10_^P^(*i*) denotes the ten nearest training-set proteomics references for H&E patch *i*. Ties were resolved according to the highest-ranked occurrence in the retrieval list. The same fixed proteomics reference bank and assignment procedure were used for held-out paired specimens and all histopathology-only cohorts; no cohort-specific retraining, reclustering or reference-bank updating was performed.

The predicted niche labels were mapped back to their original patch coordinates to generate H&E-derived niche maps. For patients with multiple WSIs, mapping was performed separately for each slide before patient-level aggregation in subsequent analyses.

In the held-out spatially paired specimens, the H&E-derived niche label at each patch location was compared with the protein-defined niche label assigned from the corresponding measured proteomics patch (Fig. 4d,e; Supplementary Fig. 6b,c). Cross-modal agreement was quantified using normalized mutual information^50^ (NMI) and the adjusted Rand index^51^ (ARI). These analyses compared the fixed CIPHER-SP-derived protein niche labels with retrieval-derived H&E assignments at matched spatial locations; neither modality was independently reclustered during concordance evaluation.

NMI and ARI were calculated separately for each held-out specimen and summarized for CODEX, ORION and the pooled held-out set. Representative paired H&E- and proteomics-derived niche maps were additionally examined to visualize spatial concordance.

## 9. Patient-level survival prediction using CIPHER-HE

The prognostic utility of CIPHER-HE representations was evaluated using patient-level overall survival (OS) prediction (Fig. 4f,g; Supplementary Fig. 7). OS was defined as the interval from surgery to death from any cause, and patients who remained alive at their last follow-up were right-censored on that date.

For each patient, the trained CIPHER-HE encoder was frozen and used to extract an embedding from every retained H&E patch. All slides from the same patient were kept within the same data partition and treated jointly as a single patient-level sample. When multiple WSIs were available for one patient, patch representations from all available slides were included in the patient-level aggregation.

Because the evaluated encoders generated embeddings of different dimensions, a trainable linear projection first mapped the frozen patch representations to a common aggregator input dimension:

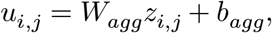

where z_i,j_ denotes the frozen representation of patch j from patient i, W_agg_ and b_agg_ are trainable projection parameters, and u_i,j_ is the projected patch representation.

The projected patch representations were aggregated using TransMIL^52^:

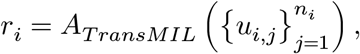

where n_i_ is the number of retained patches from patient i, A_TransMIL_ denotes the TransMIL aggregator and r_i_ is the resulting patient-level representation. The patient representation was supplied to a discrete-time survival head that estimated an interval-specific conditional hazard probability h_i,k_ for each follow-up interval *k*. More aggregator evaluations are in Supplementary Fig 7e.

Let y_i_ denote the observed event or censoring interval for patient *I*, and let δ_i_ = 1 indicate an observed death and δ_i_ = 0 indicate right censoring. The survival model was optimized by minimizing the negative log-likelihood

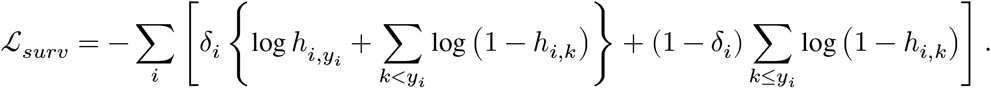

For patients with an observed event, the likelihood comprised survival through all intervals preceding y_i_ followed by an event in interval y_i_. For right-censored patients, the likelihood represented survival through the censoring interval.

The predicted probability that patient *i* remained alive through interval *k* was

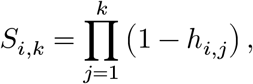

where *S*_i,k_ is the estimated survival probability through interval k. A scalar patient-level risk score was derived from the predicted survival distribution, with higher values indicating a greater predicted mortality risk.

Survival models were trained in five independent runs using different random seeds. The same internal training and validation partitions were used in each run, with the validation partition used for checkpoint selection. The five resulting models were evaluated on the internal test and external validation cohorts, and performance was summarized as the mean and standard deviation across runs. In this settings, CIPHER-HE was compared with UNI-2h^35^, CONCH^34^, Virchow v2^49^, Phikon v2^53^, Prov-GigaPath^39^, MUSK^37^, H-optimus-1^71^ and TITAN^38^ (Supplementary Fig. 7d; Supplementary Table 12). All feature encoders remained frozen during survival-model training. Survival discrimination was quantified using Harrell’s concordance index (C-index). Beyond patient-level survival prediction, the microsatellite instability (MSI) status prediction and histologic grade prediction were also evaluated and reported in Supplementary Information.

## 10. Discovery and validation of prognostic spatial biomarkers

### Patient-level ecosystem composition and candidate-niche discovery

Patient-level ecosystem analyses focused on patients with stage III colorectal cancer (Fig. 5). For each patient, niche-assigned patch counts were pooled across all available WSIs before calculating relative niche abundance. The relative abundance of niche *k* in patient *i* was defined as

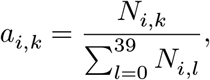

Where N_i,k_ is the number of eligible patches assigned to niche k, and l indexes the 40 protein-defined niches. The resulting 40-dimensional abundance vector summarized the patient-level tissue ecosystem.

Each patient was initially assigned according to their most abundant niche:

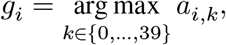

where *g_i_* denotes the predominant niche of patient *i*.

In the 930-patient XHCSU stage III discovery cohort, the minimum group size was set to 23 by dividing the number of patients by the number of niches and rounding down. Groups containing fewer than 23 patients were merged with groups whose predominant niches belonged to the same broad biological class. The resulting groups represented patient-level tissue ecosystems organized according to niche predominance.

OS was compared between each predominant-niche group and all remaining discovery patients using Kaplan–Meier estimates^72^ and two-sided log-rank tests. This exploratory analysis nominated four groups, defined by predominant Niches 12, 13, 14 and 27. Nominal P values were reported.

The four candidate niches were subsequently evaluated in the independent YCH stage III cohort using the same patient-level niche-abundance calculation and predominant-niche definition. For each candidate niche, patients for whom that niche was predominant were compared with all remaining patients. No separate niche-abundance threshold was estimated or applied in the validation cohort. Niches 14 and 27 showed concordant prognostic associations across the discovery and validation cohorts and were therefore taken forward for biological characterization, tissue-context analysis and higher-order spatial biomarker discovery.

### Molecular cellular and histological characterization of prognostic niches

Niches 14 and 27 were characterized using their protein-expression profiles, cellular composition, histological distribution and H&E morphology. To distinguish each prognostic niche from biologically related niches, Niche 14 was compared with the NK-cell-associated Niches 36 and 38, whereas Niche 27 was compared with the B-cell-associated Niches 16, 20 and 32 (Fig. 6).

In the paired spatial proteomics datasets, patient-level abundances of Niches 14 and 27 were compared according to progression status and median-dichotomized niche-abundance groups using two-sided Mann–Whitney U-tests. Progression status indicated whether disease progression or recurrence had been documented during follow-up. For these descriptive comparisons, high- and low-abundance groups were defined separately for each niche by dichotomizing patient-level abundance at the corresponding cohort median.

Histological tissue classes were assigned independently of CIPHER-HE using a DenseNet-121^54^ classifier trained on NCT-CRC-HE-100K^55^. The original classifier distinguished nine classes: adipose tissue, background, debris or necrosis, lymphocyte-rich tissue, mucus, smooth muscle, normal colorectal mucosa, cancer-associated stroma, and tumor epithelium. Seven classes were retained for subsequent analyses: adipose tissue (ADI), debris or necrosis (DEB), mucus (MUC), smooth muscle (MUS), normal colorectal mucosa (NORM), cancer-associated stroma (STR), and tumor epithelium (TUM). Background patches were excluded, as were lymphocyte-rich (LYM) predictions, which accounted for less than 1% of classified patches and were omitted from the visualization because patches containing lymphocytic infiltrates were frequently classified as STR rather than LYM.

For each niche, tissue-class composition was calculated as the fraction of eligible niche-assigned patches belonging to each retained tissue class:

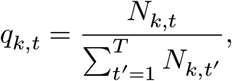

where N_k,t_ is the number of patches assigned to both niche *k* and tissue class *t*, and *T* is the number of retained tissue classes. Thus, the denominator was the total number of eligible patches assigned to the corresponding niche, and *q_k_*_,*t*_ described the histological distribution of that niche.

For pathological review, 100 H&E patches were sampled independently for each of Niches 14 and 27. For each niche, 25 patients with at least four eligible patches were randomly selected, followed by random sampling of four patches per patient. The resulting patches were anonymized, randomly ordered and independently reviewed by three pathologists who were blinded to niche assignments and patient outcomes.

#### Tissue-context-specific niche abundance and spatial-region definition

To evaluate niche abundance within specific histological environments, tissue-class-restricted abundance was defined as the proportion of a given tissue class occupied by a niche:

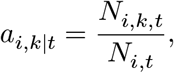

Where a_i,k∣t_ is the abundance of niche *k* within tissue class *t* for patient *i*, N_i,k,t_ is the number of patches assigned to both niche *k* and tissue class *t*, and N_i,t_ is the total number of eligible patches assigned to tissue class *t*. Patch counts were pooled across all available slides from a patient before calculating the ratio.

Tissue-class-restricted niche abundance was distinct from niche tissue-class composition. Tissue-class-restricted abundance used all patches belonging to a specified tissue class as its denominator and quantified the proportion of that tissue class occupied by the niche. By contrast, niche tissue-class composition used all eligible patches assigned to a niche as its denominator and described the distribution of that niche across histological tissue classes.

Continuous tissue-class-restricted abundances were evaluated for association with OS using Cox proportional hazards regression^73^ (Supplementary Table 14). For these cohort-specific association analyses, continuous values were standardized separately within each cohort. Hazard ratios (HRs) and 95% confidence intervals were reported per one-standard-deviation increase. Tumor-restricted Niche 14 abundance and stromal-restricted Niche 27 abundance were evaluated in the XHCSU discovery cohort, the public external cohorts and the independent YCH cohort.

For regional spatial analysis, patch-level histological classifications were mapped back to their WSI coordinates and rasterized at 1.25× magnification. Patches classified as TUM were converted into a binary tumor mask. Isolated tumor components smaller than four patch-equivalent areas were removed, followed by morphological closing using a square structuring element corresponding to one patch-grid spacing. The cleaned tumor mask defined the tumor core (TC).

The invasive front (IF) was generated by dilating the TC mask outward by two patch-grid spacings and retaining only the newly added peripheral region. Background and regions outside the tissue mask were excluded. The remaining tissue outside the TC and IF was designated adjacent stroma (AS). The TC, IF and

AS assignments were mutually exclusive, and the resulting regional maps were visually reviewed by three pathologists.TC, IF and AS represented operational spatial regions, whereas TUM and STR represented patch-level histological classes. Consequently, AS denoted residual tissue outside the TC and IF and did not necessarily consist exclusively of STR-classified patches.

### Discovery and selection of higher-order spatial biomarkers

Higher-order spatial features were calculated by integrating CIPHER-HE-derived niche assignments, histological tissue classes and the TC, IF and AS regional masks (Fig. 7; Supplementary Fig. 10; Supplementary Tables 15-19). A total of 384 features described niche abundance, local density, spatial distribution, tissue contacts, neighborhood composition and neighborhood enrichment. Additional descriptors included bounding-box area, entropy, Simpson diversity and tissue-class richness. The complete feature definitions and aggregation procedures are provided in Supplementary Notes 7 and Supplementary Table 15.

All 384 candidate spatial features were standardized in the XHCSU stage III discovery cohort and individually screened for association with OS using Cox proportional hazards regression. HRs and 95% confidence intervals were reported per one-standard-deviation increase, and associations were assessed using two-sided Wald tests. Prognostic discrimination was quantified using Harrell’s C-index^74^.

For each target niche, the significant feature with the strongest prognostic discrimination in the discovery cohort was selected for downstream modelling. Feature selection was performed exclusively in XHCSU, and the selected feature definitions were fixed before evaluation in YCH.

This procedure selected two higher-order spatial biomarkers. Tumor-tissue enrichment around Niche 14 within the TC compared the local TUM fraction surrounding Niche 14 patches with the TUM fraction across the entire TC. This feature was designated neighborhood_cls_enrichment_TUM_TC.

Stromal-tissue enrichment around Niche 27 at the IF compared the local STR fraction surrounding Niche 27 patches with the STR fraction across the entire IF. This feature was designated neighborhood_cls_enrichment_STR_IF.

### Multivariable prognostic modelling

The two selected spatial biomarkers were entered into Cox proportional hazards models together with age, sex, metastatic lymph-node burden, tumor location, pathological type, serum carcinoembryonic antigen (CEA), carbohydrate antigen 19-9 (CA19-9) and carbohydrate antigen 125 (CA125; Supplementary Table 18). Adjusted HRs and 95% confidence intervals were reported, and associations were assessed using two-sided Wald tests. The proportional hazards assumption was evaluated using scaled Schoenfeld residuals.

Three prognostic models were compared: a clinic-only model containing the clinicopathological covariates, a niches-only model containing the two selected spatial biomarkers, and a combined model containing both predictor sets. All model comparisons were performed using the same eligible patients. Patients with missing required clinical covariates were excluded using complete-case analysis.

Predictor transformations, categorical encodings, centring parameters, scaling parameters and Cox-model coefficients were determined exclusively in the XHCSU discovery cohort. The discovery-fitted models were applied to YCH using the same preprocessing parameters and coefficients. More details are in Supplementary Information.

## 11. Statistical analysis

Unless otherwise specified, all statistical tests were two-sided. Continuous variables were compared between two independent groups using Mann–Whitney U-tests, equivalent to two-sample Wilcoxon rank-sum tests, and across more than two groups using Kruskal–Wallis tests. Categorical variables were compared using Pearson’s chi-squared tests or Fisher’s exact tests, as appropriate. Where specified, P values were adjusted for multiple testing using the Benjamini–Hochberg procedure. Otherwise, nominal P values were reported. A two-sided P<0.05 was considered nominally significant unless otherwise stated.

Agreement between measured and reconstructed protein expression was evaluated using Pearson correlation coefficients and, where specified, Spearman correlation coefficients. Marker-detection performance was evaluated using the area under the precision–recall curve. Additional task-specific evaluation metrics, including F1 score, normalized mutual information and adjusted Rand index, were calculated as described in the corresponding Methods sections.

Patients were the unit of analysis for clinicopathological associations, survival analyses and prognostic-model evaluation. Specimens were the units used to summarize protein-reconstruction performance, retrieval performance and cross-modal niche agreement. Patch-level observations were not treated as independent biological replicates when specimen- or patient-level summaries were reported. All slides from the same patient were retained in the same data partition and were resampled together during patient-level bootstrap analyses.

Survival distributions were estimated using the Kaplan–Meier method and compared using two-sided log-rank tests. Associations with OS were evaluated using Cox proportional hazards regression. HRs and 95% confidence intervals were reported, and statistical significance of individual Cox-model coefficients was assessed using two-sided Wald tests. The proportional hazards assumption was evaluated using scaled Schoenfeld residuals, as described above.

For cohort-specific Cox association analyses, models were fitted separately in each cohort. Continuous niche abundances and spatial features were standardized using the cohort-specific mean and standard deviation; thus, HRs represent the change in risk associated with a one-standard-deviation increase within the corresponding cohort. Predominant-niche and higher-order spatial-feature screening analyses were exploratory and reported nominal P values.

For individual spatial biomarkers and fitted Cox models, survival discrimination was quantified using Harrell’s concordance index (C-index), with 95% confidence intervals estimated from 1,000 patient-level bootstrap resamples. Differences between models were evaluated using paired bootstrap resampling, with the same patients sampled for all compared models within each bootstrap iteration.

For the representation-based survival benchmark, the C-index was calculated separately for each of the five run-specific models in every evaluation cohort. Performance was summarized as the mean and standard deviation across the five models. These standard deviations represented variation among independently fitted models and were distinct from the uncertainty estimated using patient-level bootstrap confidence intervals. P values reported for single-feature survival associations were derived from Cox-coefficient Wald tests and did not represent tests of differences in C-index.

Computational analyses were performed using Python 3.10.19, NumPy 2.2.6, pandas 2.3.3, SciPy 1.15.3, scikit-learn 1.7.2, umap-learn 0.5.11, scikit-survival 0.25.0, lifelines 0.30.0 and statsmodels 0.14.8. Figures were generated using Matplotlib 3.10.6 and seaborn 0.13.2.

## Data Availability

Paired spatial proteomics–H&E data were obtained from the CRC CODEX in The Cancer Imaging Archive (TCIA; https://www.cancerimagingarchive.net/collection/crc_ffpe-codex_cellneighs/) and the ORION data of the Human Tumor Atlas Network (HTAN; https://data.humantumoratlas.org/publications/hta7_2022_cell_jia-ren-lin).

Public histopathology data were obtained from TCGA-COAD (https://portal.gdc.cancer.gov/projects/TCGA-COAD), TCGA-READ (https://portal.gdc.cancer.gov/projects/TCGA-READ) and the CPTAC-COAD collection in TCIA (https://www.cancerimagingarchive.net/collection/cptac-coad/). Matched CPTAC clinical data were obtained from the Proteomic Data Commons (https://proteomic.datacommons.cancer.gov/pdc/). The NCT-CRC-HE-100K and CRC-VAL-HE-7K tissue datasets used in the supplementary analyses are available from Zenodo (https://zenodo.org/records/1214456).

Access to the Xiangya Hospital of Central South University (ethics approval no. 2022020062) and Yunnan Cancer Hospital (ethics approval no. 2025-KLS154) cohorts is restricted because the datasets contain potentially identifiable clinical and pathological information. De-identified data may be made available to qualified researchers upon reasonable request to the corresponding author (Zhikang Wang), subject to approval by the relevant institutional review boards and data-access committees.

## Clinical Trial Number

Not applicable.

## Code Availability

The CIPHER source code, including model configurations and analysis scripts, will be publicly available through GitHub at https://github.com/MedCAI/CIPHER-public. Trained model weights will be deposited in Hugging Face at https://huggingface.co/Ceilinghans/CIPHER.

## Funding Declaration

Q.P. was supported by Natural Science Foundation of Hunan Province (No. 2023JJ40977); X.Y. was supported by The Scientific Research Program of FuRong Laboratory (No.2024PT5109).

## Author Contribution Declaration

L.C., Y.H., Y.F., Q.P., X.W., W.Zhu, X.Y. and Z.W. conceptualized the study. L.C., S.J., Z.H., F.L., W.Zhao and X.T. developed the computational methodology and software and performed the computational analyses.

Y.Y. contributed to spatial-proteomics analysis and biological interpretation. Y.H., Y.F., Q.P., X.W., Q.L., F.W., J.Z. and J.L. contributed to the acquisition and curation of clinical, histopathological and imaging data. T.W. contributed to statistical analysis and result interpretation. Q.P., X.W. and W.Zhu performed the histopathological review and contributed to pathological interpretation and validation. Y.F., Q.P., X.W., Q.L., J.Z. and X.Y. contributed to clinical interpretation and validation. L.C., Y.H. and S.J. prepared the figures. L.C., Y.H., Y.F., Q.P. and X.W. wrote the original draft. W.Zhu supervised the pathological evaluation, X.Y. supervised the clinical investigation, and Z.W. supervised the computational development and overall study. W.Zhu, X.Y. and Z.W. reviewed and edited the manuscript. All authors discussed the results, reviewed the manuscript and approved the final version.

## Competing Interests Statement

The authors declare no competing interests.

## Notes

### Competing Interest Statement

The authors have declared no competing interest.

### Author Declarations

The Institutional Review Board of Xiangya Hospital of Central South University gave ethical approval for this work (approval no. 2022020062). The Institutional Review Board of Yunnan Cancer Hospital gave ethical approval for this work (approval no. 2025-KLS154). The requirement for written informed consent was waived because the study used retrospective, de-identified clinical data.

